# Metabolic and Symptom-Based Signatures Distinguish Fibromyalgia from Osteoarthritis, Carpal Tunnel Syndrome, and Pain-Free Controls

**DOI:** 10.64898/2026.12.10.26370147

**Authors:** Giovanni Berardi, Gregorius Bernhard, Suleyman Ucuncuoglu, Andrew D. Schrepf, Joseph A Buckwalter, Adnan Ahmed, M. Bridget Zimmerman, Michael S. Chimenti, Eric B. Taylor, Laura A. Frey-Law, Kathleen A. Sluka

**Author notes:** **Corresponding Author** Kathleen A. Sluka Professor, Department of Physical Therapy and Rehabilitation Science, University of Iowa, 302 S. Grand Avenue, 3500 Health Sciences Academic Building, Iowa City, Iowa 52242.

## Abstract

Fibromyalgia (FM) diagnosis uses symptom-based criteria; however, their use combined with disease-specific metabolomic biomarkers may improve diagnosis and treatment. This study identified a biosignature that integrated serum metabolites with clinical features to distinguish individuals with FM from healthy controls (CON), carpal tunnel syndrome (CTS), and osteoarthritis (OA). Pain, fatigue, psychological distress, and functional impairment were highest in FM cases, followed by CTS and OA cohorts, and least in CON. Serum metabolites were measured using gas chromatography-mass spectrometry and were investigated among cohorts using univariate and pathway enrichment analyses. Thirty-four metabolites differed among those clinically diagnosed with FM to other cohorts and 15 among individuals meeting FM survey criteria (FM+) irrespective of clinical diagnosis. Over-represented metabolites occurred in several pathways including energy metabolism, branched-chain amino acid metabolism, taurine/hypotaurine and neurotransmitter-related pathways among FM cases and FM+. Using metabolites and clinical features, Receiver Operating Characteristic (ROC) analysis demonstrated strong discrimination of FM cases (AUC = 0.874) and FM+ individuals (AUC = 0.899), while Shapley Additive Explanations (SHAP) analysis revealed individual variability in clinical and metabolomic features contributing to classification. Metabolic and symptom-based variables produced strong classification performance among individuals with FM, with substantial inter-individual variability in factors driving FM prediction.

## Introduction

Fibromyalgia (FM) is a complex condition characterized by widespread pain and fatigue. A meta-analysis of 65 studies based on more than 3 million people worldwide showed the prevalence of FM is approximately 2% overall and 4% in women (1). At present, FM is diagnosed by symptoms using established criteria that focus on widespread pain, fatigue, sleep and cognitive dysfunction (2, 3); however, there are currently no diagnostic laboratory tests for this condition. A survey of 800 people with FM and 1622 physicians showed that it took an average of 2.3 years and 3.7 physicians before receiving a FM diagnosis (4), delaying initial treatment. This delayed diagnosis and treatment initiation would be dramatically reduced with the identification of clear biomarkers for FM.

Biomarkers have been defined as accurate and reproducible indicators of biological or pathogenic processes and are increasingly being used to characterize disease severity and as primary endpoints to assess treatment effects (5, 6). The most accepted underlying mechanism of FM is altered central nervous system processing of nociception and pain (7, 8). Additional studies show alterations in the immune system, and small fiber neuropathy in people with FM (7, 9–13). However, these have not led to biomarkers with good sensitivity and specificity, suggesting either multiple mechanisms underlie FM or additional unknown mechanisms are involved. Further, it is unclear if the observed alterations in the central nervous system, immune system, and small fiber neuropathy are causative, or a consequence of yet undiscovered phenomena. Prior studies have identified metabolite alterations as potential biomarkers and have reported differences in tryptophan levels, citric acid cycle metabolites, and markers of oxidative stress in individuals with FM compared to healthy controls. However, most of these studies involved relatively small sample sizes and are not yet reproduced in subsequent studies (14–18).

While symptom profiles remain central to FM diagnosis based on the gold-standard American College of Rheumatology (ACR) 2016 criteria, recent proposals suggest that integrating symptom-based assessments and biological biomarkers may enhance the diagnosis and treatment of chronic pain conditions more widely (19, 20). Other chronic conditions, such as heart disease, inflammatory arthritis and neurodegenerative diseases commonly use this approach in their diagnosis and management (21–26). The combined use of disease-specific metabolomic biomarkers and symptomology-based characteristics could lead to improved diagnosis, better monitoring of treatment response, and ultimately guide a precision medicine approach.

Therefore, the goal of this study was to identify a biosignature that integrated blood-borne metabolites with symptom-based features to distinguish individuals with FM from healthy controls, as well as from individuals with other chronic pain conditions. We hypothesized that a combined signature would provide the diagnostic ability to differentiate FM from pain-free controls and other chronic pain conditions.

## Methods

### Study Design

This was an observational cohort study to identify metabolic differences in individuals with FM compared to individuals with carpal tunnel syndrome (CTS), hip or knee osteoarthritis (OA), and pain-free controls (CON). Participants were recruited from the University of Iowa and the University of Michigan and provided written informed consent prior to enrollment. Research protocols were harmonized and approved by institutional review boards of both Universities, and the study was conducted in accordance with the Declaration of Helsinki. All participants provided written informed consent as approved by the corresponding Institutional Review Boards. For this study men and women with FM, CTS, OA, and pain-free CON were recruited to attend a single session to complete a venous blood draw and multiple self-reported outcome measures captured via REDCap (Research Electronic Data Capture). Control, CTS, and OA participants were approximately matched to the age, sex, and BMI of individuals with FM. Detailed inclusion and exclusion criteria, overall and by cohort, are provided in **Supplemental Material 1**. In brief, adults between the ages of 21 and 85 were enrolled. All participants were instructed to maintain their regular medication and supplement plan for 4 weeks prior to commencing study activity and refrain from eating or drinking anything other than water for 2 hours prior to study sessions. Participants in the clinical cohorts had a sole medical diagnosis of FM, CTS, or OA to be enrolled in the respective cohort. Control participants did not report any condition associated with, or history of, chronic pain or fatigue. Individuals with any comorbid neurological, cardiovascular, or immunological diagnoses that elicited persistent pain or which limited study participation were excluded.

### Patient Reported Surveys

#### 2016 ACR Fibromyalgia Diagnostic Survey Criteria

The ACR Fibromyalgia Diagnostic Survey is a self-report instrument that evaluates FM symptoms through two components, the Widespread Pain Index (WPI), which assesses pain in 19 body regions (score range 0–19), and the Symptom Severity Scale (SSS), which measures the severity of fatigue, unrefreshing sleep, cognitive symptoms, and additional somatic symptoms (score range 0–12) (27, 28). The FM Severity Score is tallied as the sum of the WPI and the SSS, with scores ≥13 suggesting FM (29). In addition to participants being classified with a diagnosis of FM (FM cases) we also identified individuals with scores greater than 13 as having notable symptoms associated with FM (FM+), regardless of diagnosis. Participants therefore could have been identified as a FM case, but not meet the FM+ criterion or vice versa.

#### Symptom Impact Questionnaire – Revised

Symptom impact was assessed using the Symptom Impact Questionnaire–Revised (SIQR) (30–32). The SIQR is designed to quantify symptom burden and the overall impact of chronic pain disorders on daily functioning with neutral language (revised from the Fibromyalgia Impact Questionnaire for better comparison with other cohorts without FM). It consists of 21 items across three domains, physical functioning (9 items), overall impact (2 items), and symptoms (10 items). Items are rated on an 11-point numeric scale ranging from 0 to 10, with higher scores indicating greater symptom severity or impact. Total SIQR scores range from 0 to 100 and are calculated by summing weighted domain scores, with higher scores reflecting greater chronic pain disease impact.

#### Brief Pain Inventory

Pain severity and pain-related interference were assessed using the Brief Pain Inventory (BPI) (33). Pain severity was assessed using four items rating worst, least, average, and current pain over the past 24 hours, while pain interference was measured across seven domains, including general activity, mood, walking ability, work, relationships, sleep, and enjoyment of life. All items are rated on an 11-point numeric scale ranging from 0 (“no pain” or “does not interfere”) to 10 (“pain as bad as you can imagine” or “completely interferes”). Severity and interference scores were calculated by averaging responses within each subscale, with higher scores indicating greater pain intensity and functional impact.

#### PROMIS Scales

Several PROMIS scales were assessed including fatigue, pain interference, physical function, anxiety, depression, and satisfaction with participation in social roles (see below for details). Each scale records responses on a 5-point Likert scale reflecting frequency (“never” to “always”) or intensity (“not at all” to “very much”). The sum of items for each short form generated a raw score, which was converted to standardized T-scores (mean = 50, SD = 10) based on the U.S. general population in REDCap. For each PROMIS scale, higher scores represent more of the respective construct being measured (i.e., anxiety, fatigue, or satisfaction).

#### PROMIS FatigueFM Profile

Fatigue was assessed using the PROMIS FatigueFM Profile (34). This 16-item measure evaluates the severity and impact of fatigue on daily functioning over the previous seven days. Items assess both fatigue experience and its interference with physical, mental, and social activities.

#### PROMIS SFv1.0 Pain Interference 8a

Pain-related interference was assessed using the PROMIS Pain Interference 8a short form (35). This 8-item measure assesses the extent to which pain interfered with physical, emotional, and social functioning over the past seven days.

#### PROMIS SF v2.0 Physical Function 8b

Physical functioning was assessed using the PROMIS Physical Function 8b short form (36). This 8-item scale evaluates an individual’s capability to perform a range of physical activities, including mobility, upper-extremity function, and activities of daily living, over the past seven days.

#### PROMIS SF v1.0 Anxiety 8a

Symptoms of anxiety were assessed using the PROMIS Anxiety 8a short form (37). This 8-item measure assesses symptoms of anxiety over the past seven days, including feelings of fear, nervousness, worry, and hyperarousal.

#### PROMIIS SF v1.0 Depression 8a

Depressive symptoms were assessed using the PROMIS Depression 8a short form (37). This 8-item measure assesses negative mood, cognitive symptoms, and affective aspects of depression over the previous seven days, including feelings of sadness, hopelessness, helplessness, and worthlessness.

#### PROMIS Satisfaction with Participation in Social Roles – Short Form 4a

The PROMIS Satisfaction with Participation in Social Roles and Activities Short Form 4a (REF) evaluates individuals’ perceived satisfaction with their ability to perform and engage in usual social roles and responsibilities, including work, family, and social activities, over the past seven days, consisting of 4 items.

#### Perceived Stress Scale

Perceived stress was assessed using the Perceived Stress Scale (PSS-10) (38, 39), consisting of 10 items assessing the degree to which individuals perceive their lives as stressful over the past month. Items evaluate feelings of unpredictability, uncontrollability, and overload on a 5-point Likert-type scale ranging from 0 (“never”) to 4 (“very often”), with four positively worded items reverse-scored prior to summation. Total scores range from 0 to 40, with higher scores indicating greater perceived stress.

#### Coping Strategies Questionnaire - Pain Catastrophizing Subscale

Pain catastrophizing, exaggerated, maladaptive negative cognitive and emotional responses to pain was assessed using the Pain Catastrophizing subscale of the Coping Strategies Questionnaire (CSQ) (40). The 6-item subscale assesses the frequency with which individuals engage in catastrophizing thoughts (helplessness subscale) when experiencing pain using a 7-point Likert scale ranging from 0 (“never do that”) to 6 (“always do that”). Item scores were summed to produce a total catastrophizing score, with higher scores indicating greater catastrophizing ideation.

#### Multidimensional Inventory of Subjective Cognitive Impairment

Subjective cognitive functioning was assessed using the Multidimensional Inventory of Subjective Cognitive Impairment (MISCI) (41). The MISCI is designed to assess perceived cognitive difficulties commonly reported in chronic pain populations. It evaluates multiple domains of cognitive functioning, including mental clarity, attention and concentration, memory, executive functioning, and language abilities. Items are rated on Likert-type response scales reflecting the frequency or severity of cognitive problems in daily life. Scale scores were converted to T-scores (mean = 50 and standard deviation = 10), with higher scores indicating greater subjective cognitive impairment.

#### PainDETECT

Features of neuropathic pain were assessed using the PainDETECT questionnaire (42, 43). The questionnaire assesses pain quality, pattern, and radiation through a series of symptom descriptors and temporal characteristics. Items are scored and summed to produce a total score ranging from −1 to 38. Scores ≤12 suggest a neuropathic pain component is unlikely, scores between 13 and 18 indicate an ambiguous likelihood, and scores ≥19 indicate a high likelihood of a neuropathic pain component.

#### Rapid Assessment of Physical Activity

General participation in physical activity was assessed using the Rapid Assessment of Physical Activity (RAPA) (44), a 9-item brief scale evaluating aerobic and strength/flexibility engagement. The primary RAPA scale consists of seven items that classify individuals into categories ranging from sedentary to regularly active based on the frequency and intensity of aerobic activity. The additional two items assess participation in strength training and flexibility exercises. Responses were scored according to established guidelines, with higher scores indicating greater levels of physical activity.

### Sample collection and Metabolomic Analysis

#### Blood Sample Collection, Isolation, and Cryopreservation

Blood samples were obtained through sterile venipuncture and collected in two 5mL serum separator tubes (BD Vacutainer Red Top Serum Tubes, Becton, Dickinson and Company, Franklin Lakes, NJ). Blood samples were gently inverted, then remained undisturbed in an upright position at room temperature for 30 minutes, after which were centrifuged at 1,000 x g at 4°C for 15 minutes. Serum from both tubes was isolated into a 15mL mixing tube, gently inverted, and aliquoted into microfuge tubes. All serum was stored at −80°C and remained in storage for batch analysis.

#### Metabolite Extraction and GC-MS Analysis

To extract metabolites, plasma samples were diluted in 18 volumes of ice-cold 2:2:1 methanol/acetonitrile/water containing a mixture of internal standards (D4-citric acid, D4-succinic acid, D8-valine, and U13C-labeled glutamine, glutamic acid, lysine, methionine, serine, and tryptophan; Cambridge Isotope Laboratories), where the 1-part water was composed of sample volume + water. Serum extraction mixtures were vortexed for 10 minutes at RT and rotated for 1 hour at −20°C. Mixtures were centrifuged for 10 minutes at 21,000 x g, and 150 μl of the cleared metabolite extracts were transferred to autosampler vials and dried using a SpeedVac vacuum concentrator (Thermo). Dried metabolite extracts were reconstituted in 30 μl of 11.4 mg/ml methoxyamine (MOX) in anhydrous pyridine, vortexed for 5 minutes, and heated for 1 hour at 60°C. Next, to each sample 20 μl of N,O-bis(trimethylsilyl)trifluoroacetamide (TMS) was added, samples were vortexed for 1 minute, and heated for 30 minutes at 60°C.

Derivatized samples were analyzed by GC-MS; 1 μl of derivatized sample was injected into a Trace 1300 GC (Thermo) fitted with a TraceGold TG-5SilMS column (Thermo) operating under the following conditions: split ratio = 20:1, split flow = 24 μl/minute, purge flow = 5 ml/minute, carrier mode = Constant Flow, and carrier flow rate = 1.2 ml/minute. The GC oven temperature gradient was as follows: 80°C for 3 minutes, increasing at a rate of 20°C/minute to 280°C, and holding at a temperature of 280°C for 8 minutes. Ion detection was performed by an ISQ 7000 mass spectrometer (Thermo) operated from 3.90 to 21.00 minutes in EI mode (−70eV) using selected ion monitoring (SIM).

Raw data were analyzed using TraceFinder 5.2 (Thermo). Metabolite identification and annotation required at least two ions (target + confirming) and a unique retention time that corresponded to the ions and retention time of a reference standard previously determined in-house.

#### Batch Integration and Correction

Because samples were analyzed across eight analytical batches, data from all batches were combined and integrated into a single dataset using two types of QC samples. Within each batch, a pooled sample generated from that batch’s samples prior to derivatization (local QC) was analyzed at the beginning, at a set interval during, and at the end of the analytical run. In addition, a bridging QC sample (a larger, representative pooled mix) was analyzed in every batch to link batches. In most batches, the local QCs analyzed in the interior of the run were flanked by two bridging QC injections, which were averaged to give a single bridging QC value at that position. For each batch, QC normalization factors were calculated for each metabolite by dividing bridging QC values by the adjacent local QC value. Local QCs without an adjacent bridging QC, in most cases at the end of the run, were then multiplied by the mean of these factors within that batch to impute the corresponding bridging QC values.

The imputed bridging QC values were inserted into the dataset at the run positions of their corresponding local QCs. Using all bridging QC values (measured and imputed), batch correction was performed with the QC-based random forest signal correction (QC-RFSC) algorithm in the statTarget R package (version 1.32.0; PMID: 30253838), using 500 trees. The corrected individual metabolite values were then normalized to the summed corrected metabolite values per sample (total ratiometric normalization) to control for extraction, derivatization, and/or loading effects.

### Statistical Methods

Descriptive statistics were evaluated for all study variables by cohort (FM, OA, CTS, CON). In addition to the assessment by the four cohorts, a secondary classification was used to evaluate potential for undiagnosed cases, which classified individuals from any cohort as meeting the 2016 ACR FM criteria (FM+) versus those who did not (FM-). Distributional assumption of normality was assessed with the Shapiro-Wilk test and visual inspection of Q-Q plots. The distribution of the metabolites that did not satisfy the normality assumption were skewed with extreme large values, suggesting a log-normal distribution. For these metabolites, a natural log transformation of the metabolite data was used in the analysis, with back-transformation applied on the means and mean differences in the log scale for interpretation in the original scale. These resulted in geometric means with corresponding standard deviation for cohort means and as ratio of means with 95% confidence intervals for comparison of cohort means. Data were reported as mean ± SD for continuous variables and percentages for categorical variables in text and tables and displayed as mean ± SEM in figures, with means from log-transformed data noted as geometric means. Data were analyzed using IBM SPSS Statistics (Version 31, IBM Corp, Armonk, NY), SAS (Version 9.4; SAS/STAT 15.4, SAS Institute Inc., Cary, NC) and R Studio (Version 1.4, Posit Team, 2021).

Analysis of variance (ANOVA) was used to identify metabolites that differed among study cohorts, considering initial cohorts (FM, CTS, OA, CON) and secondarily FM+ vs FM-. For the ANOVA of the 4 cohorts, Dunnett post-hoc test was applied for pairwise comparisons of FM to each of CTS, OA, and CON. Effect size was computed for each pairwise comparison, defined as the mean difference (or log mean difference for log-transformed data) divided by the pooled SD estimate from the ANOVA. To account for multiple testing across metabolites, p values were adjusted using Dunnett’s Test and the Benjamini–Hochberg false discovery rate (FDR) procedure. Metabolites with a Dunnett’s p-value below the predefined significance threshold (p<0.05) and moderate effect size ( >0.4) were used to emphasize practical and biological relevance in addition to statistical significance. To account for the possible effect of age differences among the cohorts, the same analyses were performed with age included as a covariate in the ANOVA model.

Metabolomic pathway enrichment analysis was performed to identify biological pathways over-represented among metabolites that differed significantly between 1) FM and the other study cohorts and 2) between FM+ and FM-. Metabolites identified by univariate analysis were mapped to curated metabolic pathways using MetaboAnalyst (version 6.0). Pathway enrichment was conducted using an over-representation analysis framework based on the hypergeometric test, using a reference metabolome containing all measurable metabolites. Interpretations of enriched pathways were considered using raw p-values and multiple testing correction procedures including the Holm-Bonferroni correction and the Benjamini–Hochberg false discovery rate (FDR) method. Results are visualized using MetaboAnalyst’s pathway impact and enrichment plots.

Correlations between all metabolites and self-reported clinical features were explored using Pearson Correlation coefficients. Correlation analyses were exploratory and aimed to identify potentially meaningful associations between metabolites and clinical measures, thus correction for multiple comparisons was not applied to avoid Type II error and overlooking potentially informative relationships.

A gradient-boosted tree classifier (XGBoost) (45) models were trained to separate FM from non-FM patients by using both clinical and metabolomics features. Variance of features were calculated, and near-zero features were removed from further analysis. In addition to that, known leakage variables, such as ACR Fibromyalgia Diagnostic Survey fields, were removed before training and modeling. Receiver operating characteristic (ROC) curve analysis was used to evaluate the ability of clinical and metabolomic features to discriminate individuals with 1) a diagnosis of FM (FM case) versus those without, and 2) those identified as FM+ versus FM-.

Supervised classification models were trained using selected clinical and metabolomic inputs, and model performance was assessed by calculating the area under the ROC curve (AUC) with appropriate nested cross-validation to minimize overfitting. Evaluating a model’s error and hyperparameters using the same cross-validation folds can cause biased error estimates. Therefore, we employed nested cross-validation (Nested CV) methodology which splits the data with an inner loop within an independent outer loop, for an unbiased estimate of model’s performance (46). Because the number of FM patients were much less than the rest of the cohort (70 vs 213), a scale parameter was introduced as a positive case weight to reduce the effect of imbalanced data during the model training. To improve model interpretability and identify how features contribute to model prediction and cohort discrimination at the cohort and individual level, Shapley Additive Explanations (SHAP) analysis was performed (47). SHAP values were computed to quantify the direction and magnitude of each variable’s contribution to model predictions at the individual level. Feature importance derived from SHAP analysis was used to rank clinical and metabolomic variables associated with cohort separation. All analyses were conducted using R (xgboost, caret, pROC, and shapviz) packages and statistical software.

## Results

### Participant Characteristics

A total of 283 individuals completed study assessments including 70 FM (age: 45.9±13.3, 47 female), 70 CTS (age: 47.5±12.0, 52 female), 69 OA (age: 57.0±10.9, 51 female), and 74 CON (age: 46.5±13.3, 47 female) (**Table 1**). There were a similar proportion of males and females in each cohort while the OA cohort was of older age (p<0.001). Individuals with FM reported the greatest symptom severity across surveys capturing pain intensity and interference, fatigue intensity and interference, widespread pain, neuropathic symptoms, psychological impact, and reduced physical and cognitive function (**Table 2**). Seven individuals with FM reported a concurrent history of OA while 15 reported neuropathy. Individuals in the CTS and OA cohorts reported similar symptom severity to each other, while less than FM and greater compared to the CON cohort. A total of 66 individuals met FM diagnostic criteria (FM+, score ≥ 13) and included individuals from all 3 diagnostic groups; whereas 217 were FM-, including 15 individuals diagnosed with FM, but with sub-threshold symptoms at time of study participation (**Table 2**).

**Table 1.** Participant Demographics.

|  | **FM** | **CTS** | **OA** | **CON** |
|---|---|---|---|---|
| N | 70 | 70 | 69 | 74 |
| N enrolled at University of Iowa | 49 | 60 | 46 | 64 |
| N enrolled at University of Michigan | 21 | 10 | 23 | 10 |
| Age | 45.9 ± 13.3 | 47.5 ± 12.0 | 57.0 ± 10.9<sup>a</sup> | 46.5 ± 13.3 |
| Sex (male / female) | 23 / 47 | 18 / 52 | 18 / 51 | 27 / 47 |
| BMI (n) | 30.5 ± 7.0 (49) | 33.1 ± 9.3 (59) | 31.9 ± 8.0 (46) | 29.3 ± 5.7 (64) |
| Ethnicity |  |  |  |  |
| Missing | 19 | 10 | 23 | 11 |
| Hispanic or Latino | 2 | 6 | 1 | 6 |
| Not Hispanic or Latino | 46 | 54 | 42 | 57 |
| Unknown / Prefer not to answer | 3 | 0 | 3 | 0 |
| Race |  |  |  |  |
| American Indian / Alaska Native | 0 | 0 | 0 | 0 |
| Asian | 1 | 2 | 0 | 5 |
| Native Hawaiian / Other Pacific Islander | 0 | 0 | 0 | 0 |
| Black / African American | 1 | 3 | 1 | 2 |
| White | 64 | 64 | 68 | 65 |
| Other | 2 | 1 | 0 | 1 |
| Unknown / Prefer not to answer | 2 | 0 | 0 | 1 |

FM = fibromyalgia, CTS = carpal tunnel syndrome, OA = osteoarthritis, CON = pain-free control. a = OA diff to all groups (p<.001).

**Table 2.** Participant Clinical Characteristics.

|  | **FM** | **CTS** | **OA** | **CON** |
|---|---|---|---|---|
| Number of comorbidities | 5.2 ± 2.6<sup>a</sup> (49) | 3.0 ± 2.0 (60) | 3.8 ± 2.0 (46) | 1.7 ± 1.6<sup>b</sup> (64) |
| ACR WPI | 9.4 ± 4.5<sup>a</sup> (70) | 2 ± 2.6 (70) | 2.3 ± 2.1 (69) | 0.1 ± 0.5<sup>b</sup> (74) |
| ACR SSS | 7.6 ± 2.5<sup>a</sup> (70) | 4.5 ± 3 (70) | 3.7 ± 2.5 (69) | 1.4 ± 1.7<sup>b</sup> (74) |
| ACR FM Severity Scale | 17 ± 5.9<sup>a</sup>(70) | 6.5 ± 4.7 (70) | 5.9 ± 3.9 (69) | 1.5 ± 1.8<sup>b</sup> (74) |
| ACR FM+ | 55 | 7 | 4 | 0 |
| FIQR Function subscore | 11.1 ± 7.6<sup>a</sup> (49) | 5.9 ± 6 (59) | 4.1 ± 4.4 (46) | 0.2 ± 0.6<sup>b</sup> (64) |
| FIQR Impairment subscore | 8.7 ± 5.5<sup>a</sup> (49) | 4 ± 4.6 (59) | 3 ± 4.1 (46) | 0.2 ± 0.8<sup>b</sup> (64) |
| FIQR Symptom subscore | 25.6 ± 8.4<sup>a</sup> (49) | 16.8 ± 9.3 (60) | 14.8 ± 6.5 (46) | 5.6 ± 4.2<sup>b</sup> (64) |
| FIQR Total Score | 45.4 ± 19.7<sup>a</sup> (49) | 26.6 ± 18.3 (60) | 21.9 ± 13.2 (46) | 6 ± 4.4<sup>b</sup> (64) |
| BPI Worst Pain | 6.4 ± 2.3<sup>a</sup> (68) | 4.4 ± 2.6 (70) | 4.4 ± 2.6 (54) | 0.7 ± 1.6<sup>b</sup> (73) |
| BPI Average Pain | 4.6 ± 2<sup>a</sup> (69) | 3 ± 2.3 (70) | 2.6 ± 1.8 (54) | 0.3 ± 1<sup>b</sup> (73) |
| BPI Pain Severity | 4.4 ± 2.1<sup>a</sup> (49) | 2.7 ± 2.2 (60) | 2.3 ± 1.6 (46) | 0.3 ± 0.8<sup>b</sup> (64) |
| BPI Pain Interference | 4.5 ± 2.5<sup>a</sup> (49) | 2.2 ± 2.3 (60) | 1.8 ± 1.8 (46) | 0.1 ± 0.5<sup>b</sup> (64) |
| PROMIS Fatigue FM Profile |  |  |  |  |
| Fatigue Experience | 62.6 ± 8.3<sup>a</sup> (70) | 53.2 ± 9.3 (70) | 51 ± 8.8 (69) | 43 ± 7.7<sup>b</sup> (74) |
| Social Impairment | 61.7 ± 7.4<sup>a</sup> (69) | 53.7 ± 9.2 (69) | 52.3 ± 8.6 (69) | 42.9 ± 6.7<sup>b</sup> (74) |
| Motivational Impairment | 63.4 ± 8.1<sup>a</sup> (70) | 54 ± 9.4 (70) | 52.9 ± 10.1 (69) | 42.2 ± 7.1<sup>b</sup> (74) |
| Cognitive Impairment | 61.6 ± 9.6<sup>a</sup> (70) | 54.3 ± 11 (69) | 51.8 ± 9 (69) | 43.6 ± 7.2<sup>b</sup> (73) |
| PROMIS Pain Interference 8a | 62.3 ± 7<sup>a</sup> (70) | 54.5 ± 7.3 (70) | 57.2 ± 7.5 (69) | 42.1 ± 4<sup>b</sup> (72) |
| PROMIS Physical Function 8b | 39.3 ± 5.8<sup>d</sup> (70) | 44.9 ± 6.1<sup>e</sup> (70) | 42 ± 7.2 (69) | 57.5 ± 4.6<sup>b</sup> (74) |
| Perceived Stress Scale | 20.3 ± 7.9<sup>a</sup> (69) | 15.3 ± 8.6<sup>e</sup> (70) | 11.6 ± 6.6 (69) | 9.2 ± 5.7<sup>f</sup> (74) |
| CSQ Catastrophizing score | 10.5 ± 6.9<sup>a</sup> (69) | 5.1 ± 5.9 (70) | 4 ± 4.6 (69) | 1.3 ± 2.6<sup>b</sup> (74) |
| MISCI | 46 ± 4.3<sup>a</sup> (70) | 48.8 ± 4.6 (70) | 50.7 ± 4.7 (69) | 52.9 ± 4.9<sup>g</sup> (74) |
| PROMIS Anxiety 8a | 58.8 ± 9.6<sup>a</sup> (70) | 52.9 ± 9.9 (69) | 49.7 ± 8.6 (68) | 47 ± 7.8<sup>f</sup> (74) |
| PROMIS Depression 8a | 56.5 ± 9.5<sup>a</sup> (70) | 50.7 ± 8.8 (67) | 48.7 ± 8 (69) | 43.1 ± 6.2<sup>b</sup> (74) |
| PROMIS Satisfaction with Participation in Social Roles 4a | 42.3 ± 8.2<sup>h</sup> (69) | 47.5 ± 10.3 (69) | 48.3 ± 8.8 (69) | 57.3 ± 7.1<sup>b</sup> (74) |
| PROMIS Sleep Related Impairment 8a | 61.2 ± 8.7<sup>a</sup> (69) | 55 ± 9.1 (70) | 51.3 ± 9.2 (69) | 44.4 ± 9.6<sup>b</sup> (74) |
| PainDETECT Total Score | 22.3 ± 12.4<sup>f</sup> (70) | 16.1 ± 11.3 (70) | 13.3 ± 11.1 (69) | 1.6 ± 3.2<sup>b</sup> (65) |
| RAPA aerobic score | 3.9 ± 1.2 (49) | 3.9 ± 1.3 (60) | 4.3 ± 0.8 (46) | 4.4 ± 0.9 (64) |
| RAPA strength/flexibility score | 1.2 ± 1.2 (49) | 1.3 ± 1.2 (60) | 1.7 ± 1.3 (46) | 1.1 ± 1.2 (64) |

FM = fibromyalgia, CTS = carpal tunnel syndrome, OA = osteoarthritis, CON = pain-free control, ACR = American College of Rheumatology Diagnostic Survey, WPI = widespread pain index, SSS = symptom severity score, FIQR = Fibromyalgia Impact Questionnaire-Revised, BPI = Brief Pain Inventory, CSQ = Coping Strategies Questionnaire, MISCI = Multidimensional Inventory of Subjective Cognitive Impairment, RAPA = Rapid Assessment of Physical Activity. a = FM to all cohorts (p<.001), b = CON to all cohorts (p<.001), c = OA diff to all groups (p<.001), d = FM to CTS (p<.001), e = CTS to OA (p<.05), f = CON to FM and CTS (p<.001), g = CON to all cohorts (p<.05), h = FM to all cohorts (p<.05), i = FM to CTS and CON (p<.001).

### Metabolites and Enriched Pathways Differentiating FM Cases and FM Diagnostic Survey–Positive Individuals

A total of 34 metabolites were statistically different in those with a clinical diagnosis of FM compared to other cohorts (CTS, OA, CON) while 15 metabolites differed between individuals who satisfied ACR FM Survey Diagnostic Criteria (FM+) and those who did not (FM-) (**Table 3**, **Table 4**). Significant metabolites were similar across cohorts when adjusting for age (**Table 4**, **Table 5**), except for the FM-OA comparison where 16 metabolites were identified as significant in the unadjusted analysis while 22 were in the analysis adjusted for age. Correlation analyses of individual metabolites to pain, fatigue, and all other clinical features were performed for the entire study sample, by cohort and for individuals who were FM+ (**Supplemental Material 2 – Correlation Tables**). Overall, there were significant weak to moderate (0.1 < r < 0.3) correlations with several self-report outcomes, including pain, fatigue and SIQR. Notably, there were moderate-to-strong correlations for guanosine, inosine, and ribose to the PainDETECT total score in the FM, CTS, and OA cohorts and not CON.

**Table 3.** Log and Non-Log Transformed Metabolite Concentrations with an effect size >0.4 and p<0.05 from univariate analyses comparing FM to other cohorts and individuals who satisfied ACR FM Survey Diagnostic Criteria (FM+) to those who do not (FM-). All values are natural log transformed unless noted with an asterisk.

|  | **FM** | **CTS** | **OA** | **CON** | **FM+** | **FM-** |
|---|---|---|---|---|---|---|
| Hydroxypyruvic acid | 0.857 ± 0.241 | 1.002 ± 0.27 | 0.991 ± 0.249 | 0.966 ± 0.26 | 0.862 ± 0.25 | 0.982 ± 0.255 |
| 6-Phosphogluconic acid | 0.806 ± 0.546 | 0.633 ± 0.35 |  |  |  |  |
| L-Alanine | 0.859 ± 0.293 | 0.977 ± 0.304 | 0.94 ± 0.251 | 0.967 ± 0.3 | 0.848 ± 0.304 | 0.963 ± 0.265 |
| Oxoglutaric acid* | *1.001 ± 0.25 |  | *1.098 ± 0.227 |  |  |  |
| alpha-Ketoisovaleric acid | 0.918 ± 0.239 |  | 0.973 ± 0.183 |  |  |  |
| L-Aspartic acid | 0.951 ± 0.47 | 1.118 ± 0.441 |  |  |  |  |
| beta-Alanine | 0.709 ± 0.382 | 0.963 ± 0.584 | 0.851 ± 0.469 |  |  |  |
| Citrulline | 0.896 ± 0.366 | 1.077 ± 0.314 |  |  |  |  |
| Capric acid | 0.834 ± 0.513 | 1.107 ± 0.711 |  |  |  |  |
| Erythrose | 0.701 ± 0.814 | 0.379 ± 0.326 | 0.446 ± 0.406 |  | 0.715 ± 0.853 | 0.474 ± 0.447 |
| Fumaric acid | 0.927 ± 0.203 |  | 1.07 ± 0.218 |  |  |  |
| D-Glucose | 0.862 ± 0.292 |  | 1.035 ± 0.258 | 0.972 ± 0.27 | 0.86 ± 0.292 | 0.976 ± 0.256 |
| Glucose 6-phosphate | 0.944 ± 0.269 | 0.822 ± 0.18 | 0.894 ± 0.211 |  |  |  |
| Histidine | 0.882 ± 0.38 |  | 1.036 ± 0.299 |  | 0.854 ± 0.37 | 0.985 ± 0.308 |
| L-Homoserine | 0.973 ± 0.777 | 0.738 ± 0.557 | 0.728 ± 0.371 |  |  |  |
| Hypotaurine | 0.778 ± 0.338 | 0.963 ± 0.386 | 0.918 ± 0.353 | 0.939 ± 0.377 | 0.765 ± 0.322 | 0.942 ± 0.36 |
| Hypoxanthine | 0.866 ± 0.396 | 1.044 ± 0.37 | 0.96 ± 0.339 |  | 0.853 ± 0.379 | 0.979 ± 0.366 |
| Indolelactic acid | 0.849 ± 0.239 |  |  | 0.968 ± 0.275 |  |  |
| Inosine | 1.075 ± 0.471 | 0.601 ± 0.298 | 0.808 ± 0.435 |  | 1.022 ± 0.463 | 0.775 ± 0.42 |
| Isoleucine | 0.826 ± 0.303 | 0.996 ± 0.337 | 0.946 ± 0.337 |  | 0.825 ± 0.316 | 0.955 ± 0.334 |
| Leucine | 0.807 ± 0.291 | 0.995 ± 0.318 | 0.951 ± 0.341 | 0.935 ± 0.299 | 0.805 ± 0.296 | 0.957 ± 0.331 |
| Lysine | 0.915 ± 0.283 | 1.044 ± 0.275 | 1.051 ± 0.235 |  |  |  |
| Methionine | 0.853 ± 0.281 | 1.037 ± 0.281 |  |  | 0.853 ± 0.277 | 0.955 ± 0.299 |
| Methylmalonic acid | 0.861 ± 0.237 | 0.997 ± 0.263 | 0.991 ± 0.246 | 0.968 ± 0.255 | 0.864 ± 0.245 | 0.981 ± 0.25 |
| Pelargonic acid | 0.974 ± 0.3 | 0.796 ± 0.22 | 0.833 ± 0.253 |  | 0.976 ± 0.299 | 0.86 ± 0.269 |
| O-Phosphoethanolamine | 0.938 ± 0.266 | 1.071 ± 0.242 | 1.078 ± 0.236 |  | 0.935 ± 0.263 | 1.037 ± 0.242 |
| Pentadecanoic acid* | *0.923 ± 0.223 |  | *1.049 ± 0.223 |  |  |  |
| Phenylalanine | 0.907 ± 0.224 | 1.027 ± 0.208 | 0.987 ± 0.216 |  |  |  |
| Proline* | *0.862 ± 0.342 | *1.075 ± 0.439 | *1.008 ± 0.356 |  | *0.849 ± 0.351 | *1.028 ± 0.394 |
| Pterin | 0.978 ± 0.424 | 0.82 ± 0.269 |  |  |  |  |
| Pyridoxamine | 0.852 ± 0.43 | 1.166 ± 0.649 |  |  |  |  |
| D-Ribose | 1.116 ± 0.47 | 0.82 ± 0.27 |  | 0.934 ± 0.307 |  |  |
| Serotonin | 0.437 ± 0.458 |  |  | 0.717 ± 0.766 | 0.384 ± 0.407 | 0.613 ± 0.597 |
| L-Threonine | 0.911 ± 0.36 | 1.054 ± 0.348 |  |  |  |  |
| L-Valine | 0.856 ± 0.242 | 1.006 ± 0.273 | 0.991 ± 0.249 | 0.966 ± 0.262 | 0.862 ± 0.251 | 0.982 ± 0.258 |

FM = fibromyalgia, CTS= carpal tunnel syndrome, OA = osteoarthritis, CON = pain-free controls, FM+ = satisfy ACR Diagnostic Survey Criteria, FM- = does not satisfy ACR Diagnostic Survey Criteria.

**Table 4.** Pairwise comparisons among FM to each cohort, CTS, OA, CON and among individuals who satisfied ACR FM Survey Diagnostic Criteria (FM+) to those who do not (FM-).

|  | **FM vs CTS** | **FM vs OA** | **FM vs CON** | **FM+ vs FM-** |
|  | **Mean Ratio (95% CI) [ES]<br>\*Mean Diff (95% CI) [ES]** | **Mean Ratio (95% CI) [ES]<br>\*Mean Diff (95% CI) [ES]** | **Mean Ratio (95% CI) [ES]<br>\*Mean Diff (95% CI) [ES]** | **Mean Ratio (95% CI) [ES]<br>\*Mean Diff (95% CI) [ES]** |
|---|---|---|---|---|
| Hydroxypyruvic acid | 0.85 (0.77 - 0.95) [-0.59] | 0.86 (0.78 - 0.96) [-0.54] | 0.89 (0.80 - 0.98) [-0.45] | 0.88 (0.81 - 0.94) [-0.49] |
| 6-Phosphogluconic acid | 1.27 (1.00 - 1.62) [0.4] |  |  |  |
| L-Alanine | 0.88 (0.78 - 0.99) [-0.43] |  |  | 0.88 (0.81 - 0.96) [-0.43] |
| Oxoglutaric acid* |  | *-0.10 (-0.19 - -0.01) [-0.43] |  |  |
| alpha-Ketoisovaleric acid |  |  |  |  |
| L-Aspartic acid | 0.85 (0.73 - 1.00) [-0.41] |  |  |  |
| beta-Alanine | 0.74 (0.59 - 0.92) [-0.55] |  |  |  |
| Citrulline | 0.83 (0.72 - 0.96) [-0.5] |  |  |  |
| Capric acid | 0.75 (0.58 - 0.97) [-0.44] |  |  |  |
| Erythrose | 1.85 (1.24 - 2.75) [0.62] | 1.57 (1.05 - 2.34) [0.45] |  | 1.51 (1.14 - 1.99) [0.41] |
| Fumaric acid |  | 0.87 (0.80 - 0.94) [-0.68] |  |  |
| D-Glucose |  | 0.83 (0.74 - 0.93) [-0.65] | 0.89 (0.79 - 0.99) [-0.43] | 0.88 (0.82 - 0.95) [-0.45] |
| Glucose 6-phosphate | 1.15 (1.03 - 1.28) [0.52] |  |  |  |
| Histidine |  | 0.85 (0.74 - 0.98) [-0.47] |  | 0.87 (0.79 - 0.95) [-0.42] |
| L-Homoserine | 1.32 (1.00 - 1.73) [0.4] | 1.34 (1.01 - 1.76) [0.42] |  |  |
| Hypotaurine | 0.81 (0.69 - 0.94) [-0.54] | 0.85 (0.72 - 0.99) [-0.42] | 0.83 (0.71 - 0.97) [-0.48] | 0.81 (0.73 - 0.91) [-0.53] |
| Hypoxanthine | 0.83 (0.71 - 0.97) [-0.48] |  |  |  |
| Indolelactic acid |  |  | 0.88 (0.79 - 0.98) [-0.48] |  |
| Inosine | 1.79 (1.47 - 2.18) [1.18] | 1.33 (1.09 - 1.62) [0.58] |  | 1.32 (1.14 - 1.52) [0.53] |
| Isoleucine | 0.83 (0.72 - 0.96) [-0.52] |  |  | 0.86 (0.78 - 0.95) [-0.41] |
| Leucine | 0.81 (0.70 - 0.93) [-0.6] | 0.85 (0.74 - 0.98) [-0.47] | 0.86 (0.75 - 0.99) [-0.42] | 0.84 (0.76 - 0.93) [-0.49] |
| Lysine | 0.88 (0.79 - 0.98) [-0.48] | 0.87 (0.78 - 0.97) [-0.5] |  |  |
| Methionine | 0.82 (0.73 - 0.93) [-0.63] |  |  |  |
| Methylmalonic acid | 0.86 (0.78 - 0.96) [-0.56] | 0.87 (0.78 - 0.96) [-0.54] | 0.89 (0.80 - 0.99) [-0.45] | 0.88 (0.82 - 0.95) [-0.49] |
| Pelargonic acid | 1.22 (1.08 - 1.38) [0.66] | 1.17 (1.03 - 1.32) [0.51] |  | 1.13 (1.04 - 1.24) [0.4] |
| O-Phosphoethanolamine | 0.88 (0.80 - 0.96) [-0.55] | 0.87 (0.79 - 0.96) [-0.58] |  | 0.90 (0.84 - 0.96) [-0.42] |
| Pentadecanoic acid* |  | *-0.13 (-0.21 - -0.04) [-0.57] |  |  |
| Phenylalanine | 0.88 (0.81 - 0.96) [-0.58] |  |  |  |
| Proline* | *-0.21 (-0.37 - -0.06) [-0.55] |  |  | *-0.18 (-0.29 - -0.07) [-0.47] |
| Pterin | 1.19 (1.02 - 1.39) [0.46] |  |  |  |
| Pyridoxamine | 0.73 (0.59 - 0.90) [-0.61] |  |  |  |
| D-Ribose | 1.36 (1.17 - 1.59) [0.8] |  | 1.20 (1.03 - 1.39) [0.46] |  |
| Serotonin |  |  | 0.61 (0.41 - 0.90) [-0.49] | 0.63 (0.47 - 0.82) [-0.47] |
| L-Threonine | 0.86 (0.75 - 0.99) [-0.42] |  |  |  |
| L-Valine | 0.85 (0.77 - 0.95) [-0.6] | 0.86 (0.78 - 0.96) [-0.54] | 0.89 (0.80 - 0.98) [-0.45] | 0.88 (0.81 - 0.95) [-0.48] |

FM = fibromyalgia, CTS= carpal tunnel syndrome, OA = osteoarthritis, CON = pain-free controls, FM+ = satisfy ACR Diagnostic Survey Criteria, FM- = does not satisfy ACR Diagnostic Survey Criteria.

**Table 5.** Pairwise comparisons adjusted for age among FM to each cohort, CTS, OA, CON and among individuals who satisfied ACR FM Survey Diagnostic Criteria (FM+) to those who do not (FM-).

|  | **FM vs CTS** | **FM vs OA** | **FM vs CON** | **FM+ vs FM-** |
|  | **Mean Ratio (95% CI) [ES]<br>\*Mean Diff (95% CI) [ES]** | **Mean Ratio (95% CI) [ES]<br>\*Mean Diff (95% CI) [ES]** | **Mean Ratio (95% CI) [ES]<br>\*Mean Diff (95% CI) [ES]** | **Mean Ratio (95% CI) [ES]<br>\*Mean Diff (95% CI) [ES]** |
|---|---|---|---|---|
| Hydroxypyruvic acid | 0.85 (0.77 - 0.95) [-0.61] | 0.84 (0.75 - 0.94) [-0.66] | 0.89 (0.80 - 0.98) [-0.46] | 0.87 (0.81 - 0.94) [-0.51] |
| 6-Phosphogluconic acid | 1.29 (1.01 - 1.64) [0.42] |  |  |  |
| L-Alanine | 0.88 (0.78 - 0.98) [-0.45] | 0.88 (0.78 - 0.99) [-0.44] | 0.89 (0.79 - 1.00) [-0.41] | 0.87 (0.81 - 0.95) [-0.46] |
| Oxoglutaric acid* |  |  |  |  |
| alpha-Ketoisovaleric acid |  | 0.91 (0.83 - 1.00) [-0.42] |  |  |
| L-Aspartic acid | 0.84 (0.72 - 0.99) [-0.44] |  |  |  |
| beta-Alanine | 0.73 (0.58 - 0.90) [-0.58] | 0.76 (0.60 - 0.95) [-0.5] |  |  |
| Citrulline | 0.83 (0.72 - 0.96) [-0.51] |  |  |  |
| Capric acid | 0.76 (0.58 - 0.98) [-0.43] |  |  |  |
| Erythrose | 1.87 (1.26 - 2.79) [0.63] | 1.72 (1.13 - 2.61) [0.55] |  | 1.53 (1.15 - 2.02) [0.42] |
| Fumaric acid |  | 0.87 (0.79 - 0.95) [-0.67] |  |  |
| D-Glucose |  | 0.85 (0.76 - 0.96) [-0.57] | 0.89 (0.80 - 0.99) [-0.43] | 0.89 (0.82 - 0.96) [-0.42] |
| Glucose 6-phosphate | 1.16 (1.05 - 1.28) [0.58] | 1.13 (1.01 - 1.26) [0.47] |  |  |
| Histidine |  | 0.82 (0.71 - 0.95) [-0.58] |  | 0.86 (0.78 - 0.95) [-0.43] |
| L-Homoserine |  |  |  |  |
| Hypotaurine | 0.80 (0.69 - 0.93) [-0.58] | 0.79 (0.67 - 0.93) [-0.62] | 0.82 (0.71 - 0.96) [-0.5] | 0.80 (0.72 - 0.89) [-0.58] |
| Hypoxanthine | 0.82 (0.70 - 0.95) [-0.53] | 0.82 (0.70 - 0.97) [-0.51] |  | 0.86 (0.77 - 0.95) [-0.41] |
| Indolelactic acid |  |  | 0.88 (0.79 - 0.98) [-0.48] |  |
| Inosine | 1.81 (1.48 - 2.20) [1.21] | 1.42 (1.15 - 1.74) [0.71] |  | 1.33 (1.15 - 1.54) [0.55] |
| Isoleucine | 0.82 (0.71 - 0.95) [-0.55] | 0.83 (0.72 - 0.97) [-0.52] |  | 0.86 (0.78 - 0.94) [-0.44] |
| Leucine | 0.81 (0.70 - 0.93) [-0.62] | 0.81 (0.70 - 0.94) [-0.6] | 0.86 (0.75 - 0.99) [-0.43] | 0.83 (0.76 - 0.92) [-0.52] |
| Lysine | 0.88 (0.78 - 0.98) [-0.49] | 0.86 (0.77 - 0.97) [-0.55] |  |  |
| Methionine | 0.82 (0.72 - 0.92) [-0.67] |  |  | 0.88 (0.81 - 0.96) [-0.41] |
| Methylmalonic acid | 0.86 (0.78 - 0.95) [-0.58] | 0.85 (0.76 - 0.94) [-0.64] | 0.89 (0.80 - 0.98) [-0.46] | 0.88 (0.82 - 0.94) [-0.5] |
| Pelargonic acid | 1.23 (1.09 - 1.39) [0.67] | 1.20 (1.05 - 1.36) [0.59] |  | 1.14 (1.04 - 1.24) [0.41] |
| O-Phosphoethanolamine | 0.87 (0.79 - 0.96) [-0.57] | 0.84 (0.76 - 0.93) [-0.72] |  | 0.90 (0.84 - 0.96) [-0.44] |
| Pentadecanoic acid* |  | *-0.11 (-0.20 - -0.01) [-0.49] |  |  |
| Phenylalanine | 0.88 (0.81 - 0.96) [-0.59] | 0.90 (0.82 - 0.99) [-0.48] |  |  |
| Proline* | *-0.22 (-0.38 - -0.07) [-0.59] | *-0.21 (-0.37 - -0.05) [-0.55] |  | *-0.19 (-0.30 - -0.09) [-0.5] |
| Pterin | 1.21 (1.04 - 1.40) [0.5] |  |  |  |
| Pyridoxamine | 0.73 (0.59 - 0.90) [-0.61] |  |  |  |
| D-Ribose | 1.38 (1.18 - 1.60) [0.84] |  | 1.20 (1.03 - 1.39) [0.48] |  |
| Serotonin |  |  | 0.61 (0.41 - 0.90) [-0.5] | 0.62 (0.47 - 0.81) [-0.49] |
| L-Threonine | 0.85 (0.75 - 0.98) [-0.47] |  |  |  |
| L-Valine | 0.85 (0.76 - 0.94) [-0.62] | 0.84 (0.75 - 0.94) [-0.66] | 0.89 (0.80 - 0.98) [-0.46] | 0.87 (0.81 - 0.94) [-0.5] |

FM = fibromyalgia, CTS= carpal tunnel syndrome, OA = osteoarthritis, CON = pain-free controls, FM+ = satisfy ACR Diagnostic Survey Criteria, FM- = does not satisfy ACR Diagnostic Survey Criteria.

#### FM vs CON

Initial comparison of those with FM to controls identified significant differences in several metabolites (**Table 4**). These metabolites included compounds related to energy and carbohydrate metabolism (hydroxypyruvic acid, glucose, and ribose), amino acids and branched-chain amino acids (leucine and valine), and metabolites involved in redox, vitamin, and neurotransmitter-related pathways (hypotaurine, methylmalonate, indolelactic acid, and serotonin). Pathway enrichment analysis revealed alterations in branched-chain amino acid metabolism, including valine, leucine, and isoleucine degradation, however, these findings did not remain significant after adjusting for multiple comparisons (**Figure 1A, Supplemental Material 1 – Table S1**). Results were similar when adjusting for age (**Table 5, Supplemental Material – Table S2, Figure S1A, Figure S2A, Figure S3A**).

**Figure 1.**
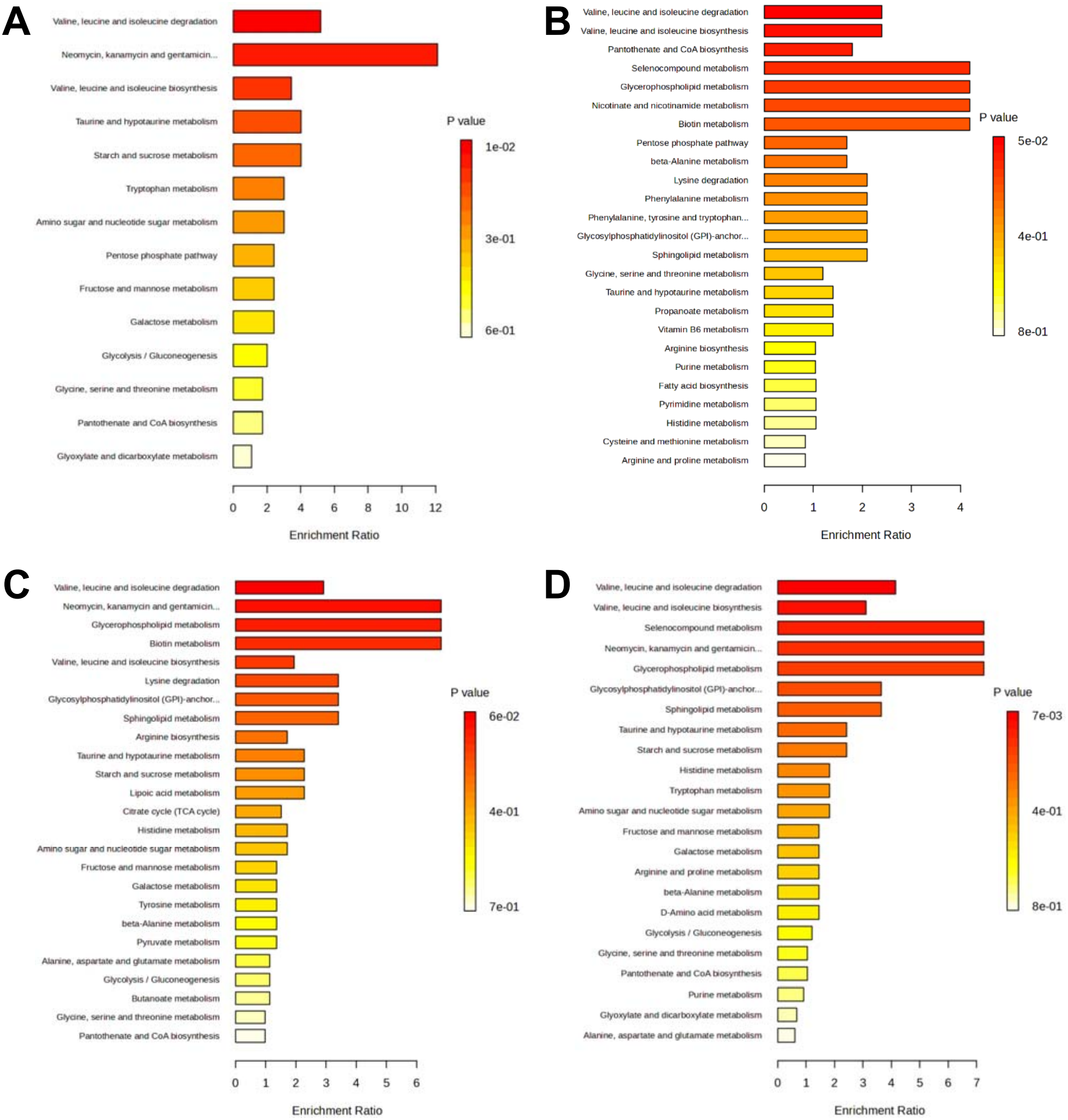
Visualization of enriched pathways when comparing FM case to a) CON, B) CTS, C) OA, and D) FM+ to FM-.

#### FM vs CTS or OA

To determine metabolomic differences unique to FM among individuals with chronic pain, we compared FM to those with OA or CTS. Across groups there were differences in intermediates of energy metabolism (hydroxypyruvic acid, erythrose, methylmalonic acid), purine metabolism (inosine), amino acids (leucine, valine, isoleucine, methylmalonate, lysine, alanine), lipid-associated metabolites (O-Phosphoethanolamine), and compounds involved in nucleotide, vitamin, and redox metabolism (hypoxanthine, inosine, pterin, hypotaurine, methylmalonate, and pyridoxamine)(**Table 3**, **Table 4**). Pathway enrichment analysis identified perturbation in branched-chain amino acids, including valine, leucine, and isoleucine biosynthesis and degradation between FM and CTS, which remained after controlling for age, however, findings did not remain significant after adjusting for multiple comparisons (**Figure 1B, Supplemental Material 1 – Table S3, Table S4, Figure S1B, Figure S2B, Figure S3B**). For comparisons to the OA group, no differences were identified in pathway enrichment analysis in the unadjusted analysis, however, when adjusting for age perturbation in branched-chain amino acids, including valine, leucine, and isoleucine biosynthesis and degradation were identified, which did not remain significant after adjusting for multiple comparisons (**Figure 1C, Supplemental Material 1 – Table S5, Table S6, Figure S1C, Figure S2C, Figure S3C**).

#### FM+ vs FM-

Similar to those with FM diagnosis, differences were observed between FM+ and FM- individuals in energy metabolism (hydroxypyruvic acid, erythrose, glucose,), amino acid metabolism (alanine, histidine, isoleucine, leucine, methionine, proline, and valine), and compounds involved in antioxidant and neurotransmitter-related processes (inosine, methylmalonate, O-phosphoethanolamine, hypotaurine, and serotonin) (**Table 3**, **Table 4**, **Table 5**). Pathway enrichment analysis also revealed similar patterns to those diagnosed clinically with FM with perturbations in valine, leucine, and isoleucine degradation significant in the unadjusted analysis, and valine, leucine, and isoleucine biosynthesis and degradation significant in the analysis adjusted for age (**Figure 1D, Supplemental Material 1 – Table S7, Table S8, Figure S1D, Figure S2D, Figure S3D**). However, these findings did not remain significant after adjusting for multiple comparisons.

### Receiver Operating Characteristic Analysis of FM Cases and FM+ Individuals

ROC and SHAP analysis were conducted to evaluate the discriminatory ability of combining metabolic and clinical features among individuals with a diagnosis of FM (FM case) versus those without, and those identified as FM+ versus FM-. Additionally, SHAP analysis demonstrates group- and individual-level variability to model predictions.

#### FM Cases vs Other Cohorts

The ROC curve demonstrated good overall classification performance, with an area under the curve (AUC) of 0.874 (95% CI: 0.827–0.920), indicating strong discriminative ability relative to chance (**Figure 2A**).

**Figure 2.**
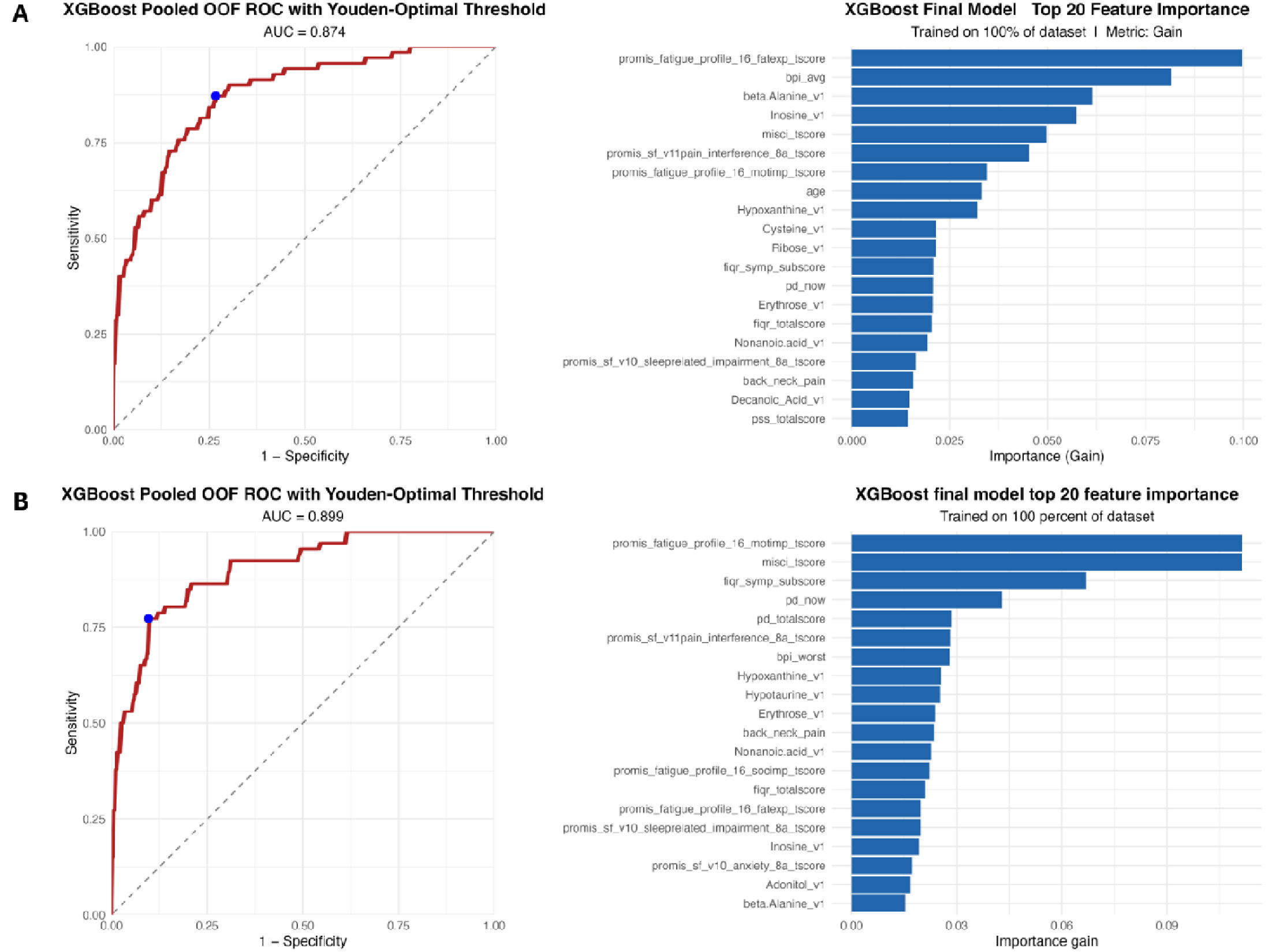
ROC curves and the top 20 features identified from discrimination analysis for A) FM cases and B) FM+.

Using the Youden index to identify the optimal decision threshold, a cutoff value of 0.144 was selected. At this threshold, the model achieved a sensitivity of 0.871 and a specificity of 0.732. The positive predictive value was 0.517, and the negative predictive value was 0.946, based on the observed prevalence in the sample.

Multiple nested cross-validation was performed to produce unbiased model performance estimates. The final proposed model (XGBoost) outperformed reference models using Logistic Regression (accuracy = 0.806, 95% CI: 0.755–0.850) and Random Forest (accuracy = 0.777, 95% CI: 0.724–0.825). These results suggest that the proposed model provides improved discrimination among individuals with a clinical diagnosis of FM to those who do not. Model feature importance was computed using the gain metric and the top 20 features are presented in **Figure 2A**. A total of 57 individuals were incorrectly identified as having FM whose clinical characteristics are presented in Supplemental Material - **Table S9**.

#### FM+ vs FM-

The ROC curve demonstrated good overall classification performance, with an AUC of 0.899 (95% CI: 0.828–0.909), indicating strong discriminative ability relative to chance (**Figure 2B**). The optimal decision threshold (Youden index) of 0.432 was selected. At this threshold, the model achieved a sensitivity of 0.773 and a specificity of 0.903. The positive predictive value was 0.708, and the negative predictive value was 0.929, based on the observed prevalence in the sample. The model demonstrates good accuracy and a favorable balance between sensitivity and specificity, supporting its potential utility for classification in this context. Model feature importance was computed using the gain metric and the top 20 features are presented in **Figure 2B**.

### SHAP Model Feature Importance at Global and Individual Levels

The SHAP waterfall plot illustrates how each feature incrementally shifted the model output toward the final predicted probability of FM. Features with positive SHAP values increased the likelihood of FM, with the magnitude of each bar reflecting the strength of the feature’s contribution. The cumulative effect of these contributions resulted in the final prediction, highlighting the relative importance and directionality of the most influential features for FM case (**Figure 3A**) and FM+ differentiation (**Figure 3C**).

**Figure 3.**
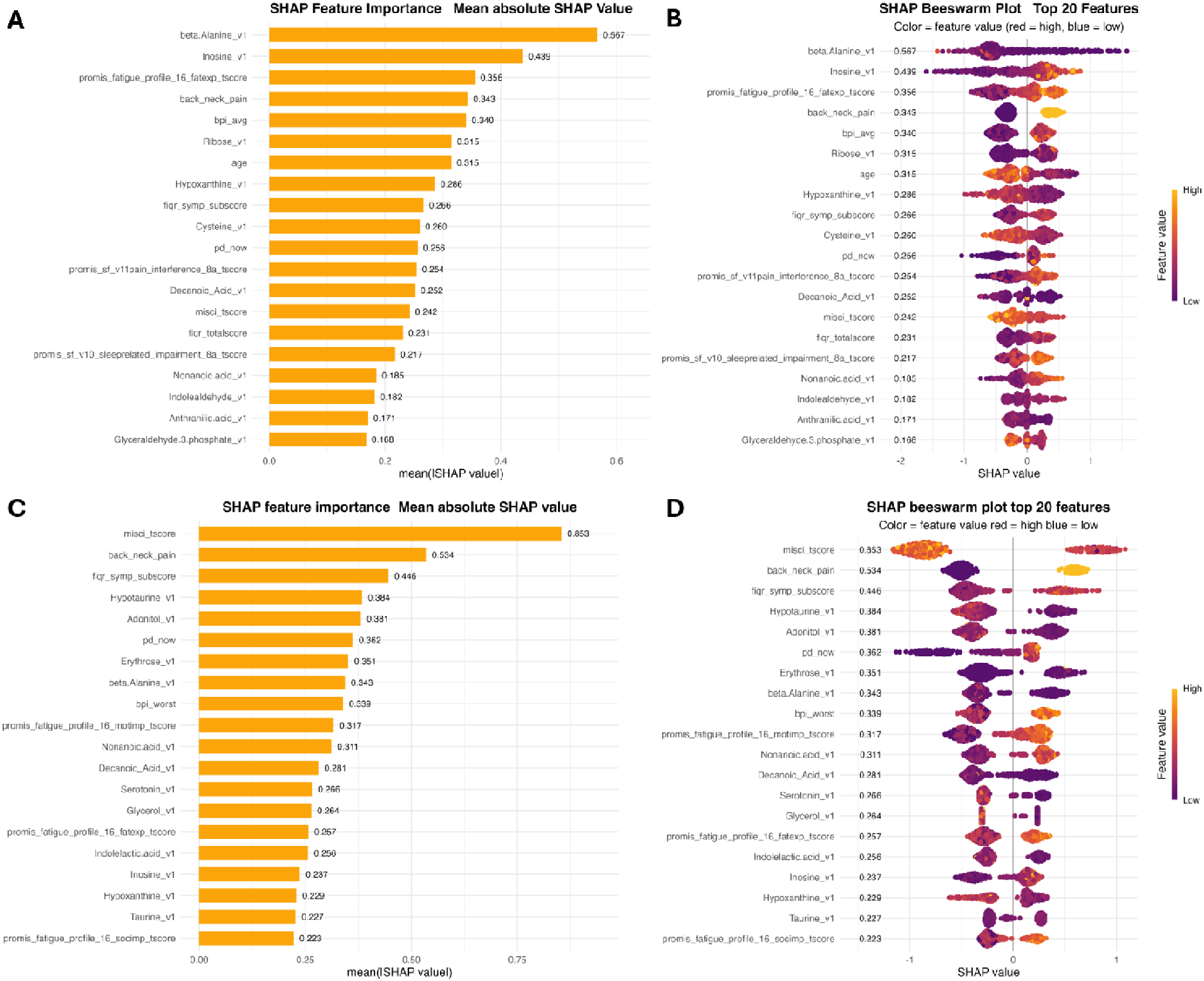
Global (waterfall plot) and individual (beeswarm plot) feature importance from SHAP analysis for FM case vs other cohorts (A and B) and FM+ vs FM- (C and D).

The SHAP beeswarm plot summarizes the distribution of feature effects across all observations for FM case (**Figure 3B**) and FM+ differentiation (**Figure 3D**). Features are ordered by mean absolute SHAP value, indicating their overall importance to the model. Each point represents an individual observation, with color denoting the feature value (low to high). The plot demonstrates that higher values of certain features consistently contributed to increased FM predictions, while lower values were associated with decreased risk, whereas other features showed more heterogeneous effects across observations. Together, the waterfall and beeswarm plots provide complementary insights into both individual-level decision logic and global feature importance, supporting the interpretability of the model.

Individual-level variability in feature contributions were evaluated across cohorts. The influence of a given feature varied between individuals and a visual representation of FM cases identified as a false negative (**Figure 4A**), true positive (**Figure 4B**), true negative (**Figure 4C**), and false positive (**Figure 4D**) are presented. The wide dispersion of SHAP values indicated substantial heterogeneity in their effects, with the same feature contributing positively to the model prediction for some individuals while contributing negatively for others. This variability suggests that the model captured non-linear and context-dependent relationships rather than uniform effects across participants. In some cases, individuals with similar feature values exhibited markedly different SHAP values, suggesting interactions with other features. Together, these patterns demonstrate that while global trends were evident, individual-level predictions were driven by unique combinations of features, underscoring the personalized nature of the model’s decision-making process.

**Figure 4.**
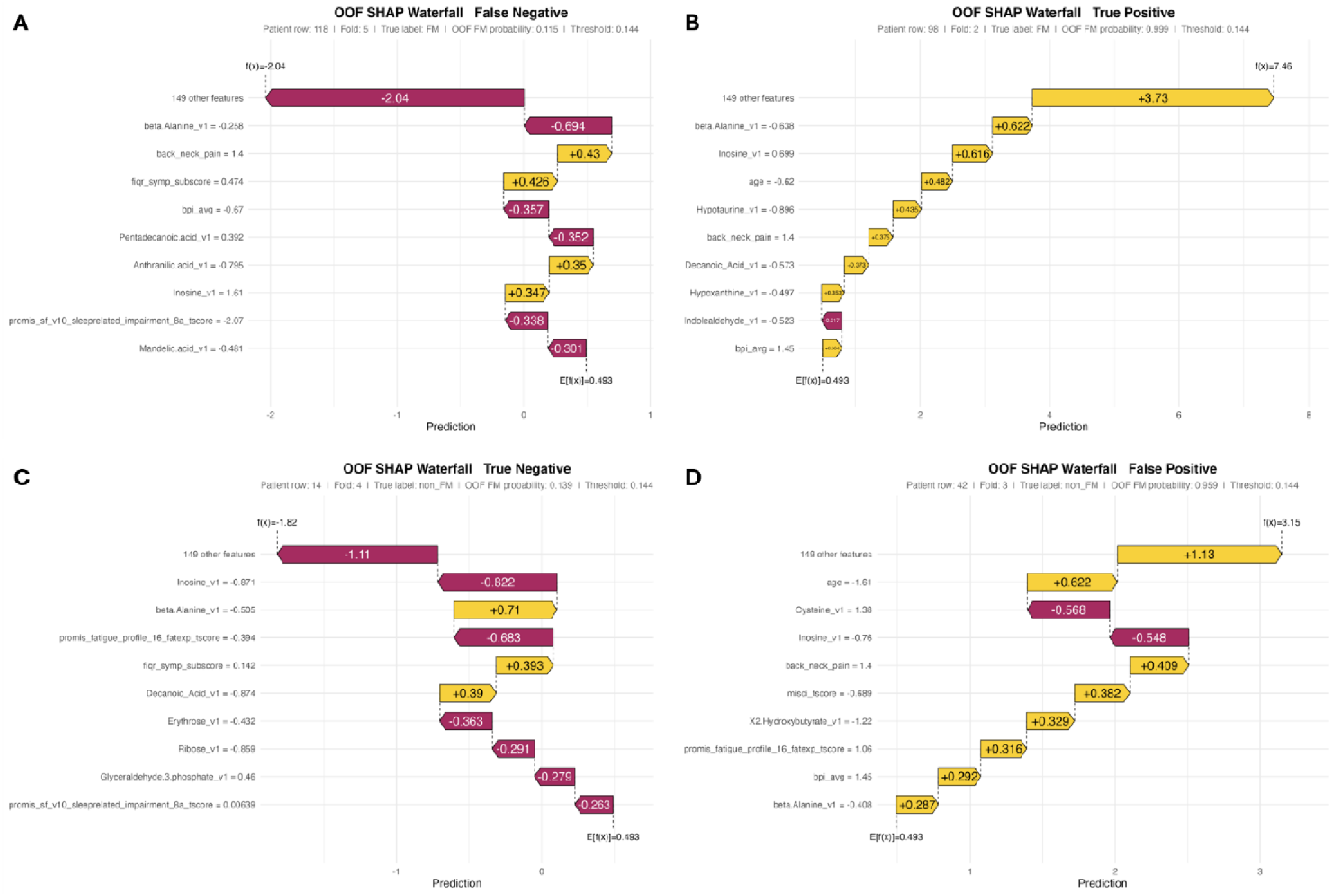
Individual level variability in feature contributions revealed by SHAP waterfall plots for a A) false negative, B) true positive, C) true negative, and D) false positive.

## Discussion

We identified a metabolomic and symptom-based biosignature that distinguished individuals with a diagnosis of FM from both pain-free controls and individuals with CTS or OA. Additionally, the integration of metabolomic and clinical features yielded strong classification performance for individuals who satisfied the 2016 ACR FM Diagnostic Survey Criteria (FM+), regardless of clinical diagnosis, supporting the use of biological and symptom-based features to characterize FM. We identified converging themes among individuals with a clinical diagnosis of FM and those who satisfy FM+ diagnostic criteria. These individuals demonstrate disturbances in amino acid metabolism, energy metabolism, and pathways involved in redox regulation and neurotransmitter function. Additionally, SHAP analysis revealed substantial heterogeneity in metabolomic and clinical feature contributions, indicating that the importance and impact of metabolomic and clinical features varied across individuals, likely contributing to the challenge thus far in identifying clear diagnostic criteria for FM.

Across comparisons a consistent finding was the alteration of branched-chain amino acid (BCAA) pathways. Leucine, valine, and isoleucine were repeatedly identified in univariate analyses and pathway enrichment analyses when comparing FM with controls, CTS, and OA, and FM+ versus FM-. Although these pathway enrichments did not survive correction for multiple comparisons, their repeated identification across FM-CON, FM-CTS, FM-OA, and FM+-FM− analyses suggests a potentially robust biological signal. These data suggest that disruptions in amino acid metabolism may represent metabolic features of FM. BCAAs play a role in energy production, mitochondrial function, protein synthesis, and neurotransmitter regulation (49–54). Altered BCAA metabolism has been implicated in fatigue, impaired muscle energetics, and central nervous system dysfunction, all of which have been reported in FM (49, 55–57). Alterations in energy metabolism represented a second recurring theme. Several metabolites involved in carbohydrate and energy metabolism metabolism differed between FM and comparison groups. Metabolites contributing to these pathways included hydroxypyruvic acid, glucose, ribose, and erythrose. Collectively, these results support growing evidence that FM may involve disturbances in cellular bioenergetics and mitochondrial function (58–61). Such alterations could contribute to fatigue, reduced physical function, and exercise intolerance commonly reported by individuals with FM (7, 8, 62, 63). The repeated observation that these pathways differentiated FM not only from pain-free controls but also from CTS and OA suggests pathophysiology specific to FM. Additionally, these findings were observed across those with a clinical diagnosis of FM and those who were FM+, suggesting that metabolic abnormalities may be associated with symptomology rather than diagnosis alone. Furthermore, the observation that guanosine, inosine, and ribose were moderately correlated with PainDETECT scores across FM, CTS, and OA cohorts, but not controls, suggests that purine and energy-related metabolic pathways may be linked to neuropathic mechanisms of pain rather than fibromyalgia alone.

We also observed alterations in metabolites involved in taurine/hypotaurine metabolism and neurotransmitter-related pathways, including serotonin, kynurenine, and indolelactic acid. These findings are particularly relevant to those with FM given the central role of altered sensory processing (64, 65). Taurine pathways are involved in neuromodulation, antioxidant defense, and regulation of neuronal excitability, while serotonin is linked to pain modulation, mood regulation, sleep, and fatigue (66–69). Altered concentrations of serotonin and hypotaurine in FM and FM+ groups may reflect mechanisms contributing to central sensitization and the symptom presentation of FM (70, 71). Metabolic alterations associated with both energy metabolism and neurotransmitter regulation suggests multi-level system involvement, where peripheral metabolic alterations may interact with central nervous system mechanisms.

Important strengths of the study were the consistent metabolic differences seen among clinically distinct comparison cohorts (FM, CTS, OA) and pain-free controls. Prior metabolomic investigations have compared FM solely to healthy controls (14, 17, 56), limiting understanding of whether metabolic alterations reflect FM-specific biology or chronic pain more generally. Although CTS and OA participants demonstrated elevated symptom burden relative to controls, the FM cohort consistently exhibited the highest symptom burden alongside a unique metabolic profile. These findings suggest that individuals with FM who have an elevated symptom phenotype, may experience metabolic dysregulation.

The analysis based on fulfillment of ACR diagnostic survey criteria provides multiple insights. The metabolomic profile of FM+ individuals has some similarities to individuals with a clinical diagnosis of FM, particularly with respect to BCAA metabolism, taurine/hypotaurine pathways, and energy metabolism, likely in part because most FM+ were in fact diagnosed with FM (83%). These findings suggest that characteristic symptoms that define FM may reflect an underlying biological phenotype. This was further supported by the observation that among individuals with a clinical diagnosis of FM, 7 had a concurrent diagnosis of OA and 15 reported concurrent neuropathy. Despite the diagnostic overlap, individuals with a characteristic FM presentation demonstrated a distinct metabolomic profile. However, this finding should be further investigated in a larger sample of individuals with varying clinical diagnoses and symptom severities. Indeed, in the current study, the clinical utility of combining metabolomic and symptom-based features using an ROC and SHAP analyses further demonstrated this potential. FM cases and FM+ individuals were discriminated by combining metabolomic and symptom-based features, and there was significant overlap among metabolic and symptom-based features between FM cases and FM+ individuals. Specific to self-report symptom surveys; fatigue, pain, pain interference, cognitive impairment, and symptom impact were identified in both analyses. Additionally, there was consistency among metabolite features with energy metabolism, neuromodulation, and antioxidant defense that discriminated FM cases and FM+ individuals.

The growing interest in combining symptom and mechanism-based approaches to chronic pain classification (20) may help identify individuals exhibiting an FM-like phenotype even when another primary diagnosis is present and even among those with chronic overlapping pain conditions (COPCs). This approach may provide guidance in clinical decision making as shown in other chronic conditions such as Alzheimer’s disease (72), breast cancer (73), sepsis (74), and cardiovascular disease (75, 76).

While the discriminative analyses provide unique insights, SHAP analyses demonstrated that classification was not driven by a single biomarker but rather by a variety of clinical and metabolic variables. This finding aligns with the current understanding of FM as a heterogeneous condition involving multiple interacting biopsychosocial mechanisms. The ability to visualize feature contributions at both the cohort and individual level represents an important step toward precision medicine approaches in FM, where diagnostic and treatment decisions may ultimately be informed by personalized biopsychosocial profiles. Interestingly, examination of false-positive classifications revealed that these individuals frequently exhibited feature profiles that hovered between FM and non-FM classification. Several false-positive participants met FM survey criteria or reported elevated pain, fatigue, psychological distress, sleep impairment, and cognitive symptoms, all consistent with the clinical profile of FM. These findings raise the possibility that some model "errors" may instead represent individuals with overlapping or evolving FM-like phenotypes that are not captured by diagnostic criteria. Future longitudinal studies will be needed to determine whether such individuals later develop clinically recognized FM or represent distinct pain subgroups with similar metabolic characteristics.

Several limitations should be considered. First, the cross-sectional design prevents determination of causality, and it remains unclear whether the identified metabolic alterations contribute to FM development or arise secondary to chronic symptoms. Second, while the sample was relatively large for a metabolomics study, external validation in larger, independent cohorts is necessary for further generalization. Third, factors such as diet, medications, physical activity patterns, and other lifestyle variables were not controlled for and may influence metabolomic profiles. Finally, targeted GC-MS analysis captures only a subset of the human metabolome, and additional pathways may be identified through broader untargeted approaches.

## Conclusion

In conclusion, FM was associated with ametabolic signature characterized by alterations in branched-chain amino acid metabolism, energy metabolism, taurine/hypotaurine pathways, and neurotransmitter-related processes. These alterations were evident when comparing FM with both healthy controls and other chronic pain conditions and were similarly observed in individuals meeting FM diagnostic survey criteria regardless of their primary diagnosis. When integrated with symptom-based measures, these metabolic features provided strong classification performance and may represent a promising step toward objective biomarkers for classifying FM. Future studies should focus on longitudinal evaluation in a larger cohort, distinguish subtypes or endophenotypes in FM, and determine whether these symptom-metabolic signatures can guide diagnosis, prognosis, or individualized treatment strategies.

## Data Availability

All data produced are available online at Metabolomics Workbench once peer reviewed submission is accepted.

## Funding Statement

Research reported in this publication was supported by the National Institute of Arthritis and Musculoskeletal and Skin Diseases (UM1TR004403), the National Institute of Diabetes and Digestive and Kidney Diseases (R01 DK138664), and the National Center for Advancing Translational Sciences (UM1TR004403). The content is solely the responsibility of the authors and does not necessarily represent the official views of the National Institutes of Health.

## Conflict of Interest Statement

The authors have declared that no conflict of interest exists.

## Acknowledgements

Services were provided by the University of Iowa’s Fraternal Order of Eagles Diabetes Research Center Metabolomics Core Facility and the Institute for Clinical and Translational Science (ICTS), NIH awards to the ICTS did not provide direct funding for this project.

## Author Contributions – CRediT Statement

Conceptualization: GBerardi, EBT, ADS, LAFL, KAS

Data Curation: GBerardi, GBernhard, AA, EBT, ADS, MBZ, SU, MSC

Formal Analysis: GBerardi, AA, MBZ, SU, MSC

Funding Acquisition: EBT, ADS, LAFL, KAS

Investigation: GBerardi, GBernhard

Methodology: GBerardi, GBernhard, EBT, ADS, LAFL, KAS

Project Administration: GBerardi, GBernhard

Resources: GBerardi, GBernhard Software:

Supervision: GBerardi, MSC, LAFL, KAS

Validation: GBerardi, MBZ, SU, MSC

Visualization: GBerardi, MBZ, SU, MSC

Writing – original draft: GBerardi, LAFL, KAS

Writing – review and editing: GBerardi, GBernhard, AA, EBT, ADS, JAB, MBZ, SU, MSC, LAFL, KAS

## Notes

### Competing Interest Statement

The authors have declared no competing interest.

### Author Declarations

Participants were recruited from the University of Iowa and the University of Michigan and provided written informed consent prior to enrollment. Research protocols were harmonized and approved by institutional review boards of both Universities, and the study was conducted in accordance with the Declaration of Helsinki.

## References

1. Heidari F, Afshari M, and Moosazadeh M. Prevalence of fibromyalgia in general population and patients, a systematic review and meta-analysis. Rheumatol Int. 2017;37(9):1527–39.

2. Wolfe F. How to use the new American College of Rheumatology fibromyalgia diagnostic criteria. Arthritis Care Res (Hoboken). 2011;63(7):1073–4.

3. Wolfe F, Clauw DJ, Fitzcharles MA, Goldenberg DL, Hauser W, Katz RL, et al. 2016 Revisions to the 2010/2011 fibromyalgia diagnostic criteria. Semin Arthritis Rheum. 2016;46(3):319–29.

4. Choy E, Perrot S, Leon T, Kaplan J, Petersel D, Ginovker A, and Kramer E. A patient survey of the impact of fibromyalgia and the journey to diagnosis. BMC health services research. 2010;10:102.

5. Group BDW. Biomarkers and surrogate endpoint: preferred definisition and conceptual framework. Clin Pharmacol Ther. 2001;69:89–95.

6. Strimbu K, and Tavel JA. What are biomarkers? Curr Opin HIV AIDS. 2010;5(6):463–6.

7. Sluka KA, and Clauw DJ. Neurobiology of fibromyalgia and chronic widespread pain. Neurosci. 2016;338:114–29.

8. Clauw DJ. Fibromyalgia: a clinical review. J American Med Assn. 2014;311(15):1547–55.

9. Mendieta D, la Cruz-Aguilera DL, Barrera-Villalpando MI, Becerril-Villanueva E, Arreola R, Hernandez-Ferreira E, et al. IL-8 and IL-6 primarily mediate the inflammatory response in fibromyalgia patients. J Neuroimmunol. 2016;290:22–5.

10. Uceyler N, Hauser W, and Sommer C. Systematic review with meta-analysis: cytokines in fibromyalgia syndrome. BMC Musculoskelet Disord. 2011;12:245.

11. Serra J, Collado A, Sola R, Antonelli F, Torres X, Salgueiro M, et al. Hyperexcitable C nociceptors in fibromyalgia. Ann Neurol. 2014;75(2):196–208.

12. Uceyler N, Zeller D, Kahn AK, Kewenig S, Kittel-Schneider S, Schmid A, et al. Small fibre pathology in patients with fibromyalgia syndrome. Brain. 2013;136(Pt 6):1857–67.

13. Oaklander AL, Herzog ZD, Downs HM, and Klein MM. Objective evidence that small-fiber polyneuropathy underlies some illnesses currently labeled as fibromyalgia. Pain. 2013;154(11):2310–6.

14. Clos-Garcia M, Andrés-Marin N, Fernández-Eulate G, Abecia L, Lavín JL, van Liempd S, et al. Gut microbiome and serum metabolome analyses identify molecular biomarkers and altered glutamate metabolism in fibromyalgia. EBioMedicine. 2019;46:499–511.

15. Piras C, Pibiri M, Conte S, Ferranti G, Leoni VP, Liggi S, et al. Metabolomics analysis of plasma samples of patients with fibromyalgia and electromagnetic sensitivity using GC-MS technique. Sci Rep. 2022;12(1):21923.

16. Malatji BG, Mason S, Mienie LJ, Wevers RA, Meyer H, van Reenen M, and Reinecke CJ. The GC-MS metabolomics signature in patients with fibromyalgia syndrome directs to dysbiosis as an aspect contributing factor of FMS pathophysiology. Metabolomics. 2019;15(4):54.

17. Malatji BG, Meyer H, Mason S, Engelke UFH, Wevers RA, van Reenen M, and Reinecke CJ. A diagnostic biomarker profile for fibromyalgia syndrome based on an NMR metabolomics study of selected patients and controls. BMC Neurol. 2017;17(1):88.

18. Piras C, Conte S, Pibiri M, Rao G, Muntoni S, Leoni VP, et al. Metabolomics and psychological features in fibromyalgia and electromagnetic sensitivity. Sci Rep. 2020;10(1):20418.

19. Davis KD, Aghaeepour N, Ahn AH, Angst MS, Borsook D, Brenton A, et al. Discovery and validation of biomarkers to aid the development of safe and effective pain therapeutics: challenges and opportunities. Nat Rev Neurol. 2020;16(7):381–400.

20. KA S, TD W, SP S, PA L, T B, EO B, et al. Predicting chronic postsurgical pain: the acute to chronic pain signatures program (A2CPS). Pain. 2023;164(9).

21. Aletaha D, Neogi T, Silman AJ, Funovits J, Felson DT, Bingham CO, III, et al. 2010 Rheumatoid arthritis classification criteria: an American College of Rheumatology/European League Against Rheumatism collaborative initiative. Arthritis Rheum. 2010;62(9):2569–81.

22. Roethlin K, Usman H, and Ahmed Z. Recent advances in cardiovascular biomarkers: innovations in early detection, risk prediction, and treatment monitoring. Biomark Med. 2026;20(11):723–31.

23. Szekanecz Z, Gunkl-Tóth L, Szamosi S, van der Woude D, McInnes I, and Nagy G. Diagnostic, prognostic and therapeutic biomarkers in rheumatoid arthritis. Nat Rev Rheumatol. 2026;22(8):496–513.

24. Netala VR, Hou T, Wang Y, Zhang Z, and Teertam SK. Cardiovascular Biomarkers: Tools for Precision Diagnosis and Prognosis. Int J Mol Sci. 2025;26(7).

25. Koníčková D, Menšíková K, Tučková L, Hényková E, Strnad M, Friedecký D, et al. Biomarkers of Neurodegenerative Diseases: Biology, Taxonomy, Clinical Relevance, and Current Research Status. Biomedicines. 2022;10(7).

26. Bonomi S, Oltra E, and Alberio T. In Search of Molecular Correlates of Fibromyalgia: The Quest for Objective Diagnosis and Effective Treatments. Int J Mol Sci. 2025;26(19).

27. Wolfe F, Clauw DJ, Fitzcharles M-A, Goldenberg DL, Häuser W, Katz RL, et al. 2016 Revisions to the 2010/2011 fibromyalgia diagnostic criteria. Semin Arthritis Rheum. 2016;46(3):319–29.

28. Wolfe F, Clauw DJ, Fitzcharles MA, Goldenberg DL, Katz RS, Mease P, et al. The American College of Rheumatology preliminary diagnostic criteria for fibromyalgia and measurement of symptom severity. Arthritis Care Res (Hoboken). 2010;62(5):600–10.

29. Wolfe F, Walitt BT, Rasker JJ, Katz RS, and Häuser W. The Use of Polysymptomatic Distress Categories in the Evaluation of Fibromyalgia (FM) and FM Severity. J Rheumatol. 2015;42(8):1494–501.

30. Bennett RM, Friend R, Jones KD, Ward R, Han BK, and Ross RL. The Revised Fibromyalgia Impact Questionnaire (FIQR): validation and psychometric properties. Arthritis Res Ther. 2009;11(4):R120.

31. Friend R, and Bennett RM. Distinguishing fibromyalgia from rheumatoid arthritis and systemic lupus in clinical questionnaires: an analysis of the revised Fibromyalgia Impact Questionnaire (FIQR) and its variant, the Symptom Impact Questionnaire (SIQR), along with pain locations. Arthritis Res Ther. 2011;13(2):R58.

32. Friend R, Bennett RM, Aebischer JH, St John AW, and Jones KD. Validating the revised Symptom Impact Questionnaire with a proposed fibromyalgia phenotype using experimentally-induced pain and patient self-reports. Clin Exp Rheumatol. 2021;39 Suppl 130(3):137–43.

33. Cleeland CS, and Ryan KM. Pain assessment: global use of the Brief Pain Inventory. Ann Acad Med Singapore. 1994;23(2):129–38.

34. Kratz AL, Schilling S, Goesling J, and Williams DA. The PROMIS FatigueFM Profile: a self-report measure of fatigue for use in fibromyalgia. Qual Life Res. 2016;25(7):1803–13.

35. Amtmann D, Cook KF, Jensen MP, Chen WH, Choi S, Revicki D, et al. Development of a PROMIS item bank to measure pain interference. Pain. 2010;150(1):173–82.

36. Cella D, Riley W, Stone A, Rothrock N, Reeve B, Yount S, et al. The Patient-Reported Outcomes Measurement Information System (PROMIS) developed and tested its first wave of adult self-reported health outcome item banks: 2005-2008. J Clin Epidemiol. 2010;63(11):1179–94.

37. Pilkonis PA, Choi SW, Reise SP, Stover AM, Riley WT, and Cella D. Item banks for measuring emotional distress from the Patient-Reported Outcomes Measurement Information System (PROMIS®): depression, anxiety, and anger. Assessment. 2011;18(3):263–83.

38. Cohen S, Kamarck T, and Mermelstein R. A global measure of perceived stress. J Health Soc Behav. 1983;24(4):385–96.

39. Cohen S. The social psychology of health. Thousand Oaks, CA, US: Sage Publications, Inc; 1988:31–67.

40. Rosenstiel AK, and Keefe FJ. The use of coping strategies in chronic low back pain patients: relationship to patient characteristics and current adjustment. Pain. 1983;17(1):33–44.

41. Kratz AL, Schilling SG, Goesling J, and Williams DA. Development and initial validation of a brief self-report measure of cognitive dysfunction in fibromyalgia. The journal of pain : official journal of the American Pain Society. 2015;16(6):527–36.

42. Freynhagen R, Baron R, Gockel U, and Tolle TR. painDETECT: a new screening questionnaire to identify neuropathic components in patients with back pain. Curr Med Res Opin. 2006;22(10):1911–20.

43. Gauffin J, Hankama T, Kautiainen H, Hannonen P, and Haanpaa M. Neuropathic pain and use of PainDETECT in patients with fibromyalgia: a cohort study. BMC Neurol. 2013;13:21.

44. Topolski TD, LoGerfo J, Patrick DL, Williams B, Walwick J, and Patrick MB. The Rapid Assessment of Physical Activity (RAPA) among older adults. Prev Chronic Dis. 2006;3(4):A118.

45. Chen T, and Guestrin C. Proceedings of the 22nd ACM SIGKDD International Conference on Knowledge Discovery and Data Mining. San Francisco, California, USA: Association for Computing Machinery; 2016:785–94.

46. Varma S, and Simon R. Bias in error estimation when using cross-validation for model selection. BMC Bioinformatics. 2006;7:91.

47. Ponce-Bobadilla AV, Schmitt V, Maier CS, Mensing S, and Stodtmann S. Practical guide to SHAP analysis: Explaining supervised machine learning model predictions in drug development. Clin Transl Sci. 2024;17(11):e70056.

48. Sud M, Fahy E, Cotter D, Azam K, Vadivelu I, Burant C, et al. Metabolomics Workbench: An international repository for metabolomics data and metadata, metabolite standards, protocols, tutorials and training, and analysis tools. Nucleic Acids Res. 2016;44(D1):D463–70.

49. Choi BH, Hyun S, and Koo SH. The role of BCAA metabolism in metabolic health and disease. Exp Mol Med. 2024;56(7):1552–9.

50. Cummings NE, Williams EM, Kasza I, Konon EN, Schaid MD, Schmidt BA, et al. Restoration of metabolic health by decreased consumption of branched-chain amino acids. J Physiol. 2018;596(4):623–45.

51. Yu D, Richardson NE, Green CL, Spicer AB, Murphy ME, Flores V, et al. The adverse metabolic effects of branched-chain amino acids are mediated by isoleucine and valine. Cell Metab. 2021;33(5):905–22.e6.

52. Nie C, He T, Zhang W, Zhang G, and Ma X. Branched Chain Amino Acids: Beyond Nutrition Metabolism. Int J Mol Sci. 2018;19(4).

53. Sperringer JE, Addington A, and Hutson SM. Branched-Chain Amino Acids and Brain Metabolism. Neurochem Res. 2017;42(6):1697–709.

54. Fernstrom JD. Branched-chain amino acids and brain function. J Nutr. 2005;135(6 Suppl):1539s–46s.

55. Menzies V, Starkweather A, Yao Y, Kelly DL, Garrett TJ, Yang G, et al. Exploring Associations Between Metabolites and Symptoms of Fatigue, Depression and Pain in Women With Fibromyalgia. Biol Res Nurs. 2021;23(1):119–26.

56. Rus A, López-Sánchez JA, Martínez-Martos JM, Ramírez-Expósito MJ, Molina F, Correa-Rodríguez M, and Aguilar-Ferrándiz ME. Predictive Ability of Serum Amino Acid Levels to Differentiate Fibromyalgia Patients from Healthy Subjects. Mol Diagn Ther. 2024;28(1):113–28.

57. Yudkoff M. Brain metabolism of branched-chain amino acids. Glia. 1997;21(1):92–8.

58. Macchi C, Giachi A, Fichtner I, Pedretti S, Sarzi-Puttini P, Mitro N, et al. Mitochondrial function in patients affected with fibromyalgia syndrome is impaired and correlates with disease severity. Sci Rep. 2024;14(1):30247.

59. Meeus M, Nijs J, Hermans L, Goubert D, and Calders P. The role of mitochondrial dysfunctions due to oxidative and nitrosative stress in the chronic pain or chronic fatigue syndromes and fibromyalgia patients: peripheral and central mechanisms as therapeutic targets? Expert Opin Ther Targets. 2013;17(9):1081–9.

60. Favero G, Bonomini F, Franco C, and Rezzani R. Mitochondrial Dysfunction in Skeletal Muscle of a Fibromyalgia Model: The Potential Benefits of Melatonin. Int J Mol Sci. 2019;20(3).

61. Israel L, Furer V, Levin-Zaidman S, Dezorella N, Brontvein O, Ablin JN, and Gross A. Mitochondrial structural alterations in fibromyalgia: a pilot electron microscopy study. Clin Exp Rheumatol. 2024;42(6):1215–23.

62. Williams DA, and Clauw DJ. Fibromyalgia. N Engl J Med. 2026;395(3):267–77.

63. Berardi G, Eble C, Hunter SK, and Bement MH. Localized Pain and Fatigue during Recovery from Submaximal Resistance Exercise in People with Fibromyalgia. Phys Ther. 2023.

64. Staud R. Evidence of involvement of central neural mechanisms in generating fibromyalgia pain. Curr Rheumatol Rep. 2002;4(4):299–305.

65. Gregory NS, and Sluka KA. Anatomical and physiological factors contributing to chronic muscle pain. Curr Top Behav Neurosci. 2014;20:327–48.

66. Kilb W, and Fukuda A. Taurine as an Essential Neuromodulator during Perinatal Cortical Development. Front Cell Neurosci. 2017;11:328.

67. Surai PF, Earle-Payne K, and Kidd MT. Taurine as a Natural Antioxidant: From Direct Antioxidant Effects to Protective Action in Various Toxicological Models. Antioxidants (Basel). 2021;10(12).

68. Alfaro-Rodríguez A, Reyes-Long S, Roldan-Valadez E, González-Torres M, Bonilla-Jaime H, Bandala C, et al. Association of the Serotonin and Kynurenine Pathways as Possible Therapeutic Targets to Modulate Pain in Patients with Fibromyalgia. Pharmaceuticals (Basel). 2024;17(9).

69. Hazrati E, Eftekhar SP, Mosaed R, Shiralizadeh Dini S, and Namazi M. Understanding the kynurenine pathway: A narrative review on its impact across chronic pain conditions. Mol Pain. 2024;20:17448069241275097.

70. Schweiger V, Ganz B, Secchettin E, Nizzero M, Polati L, Picelli A, et al. Targeting Key Mechanisms of Nutraceuticals in Chronic Pain: A Narrative Review. Nutrients. 2026;18(21).

71. Martins-Alves F, and Almeida A. Pain Mechanisms in Fibromyalgia: An Integrative Narrative Review of Central, Peripheral, Neuroimmune, and Psychobiological Factors. Biomedicines. 2026;14(9).

72. Yi F, Yang H, Chen D, Qin Y, Han H, Cui J, et al. XGBoost-SHAP-based interpretable diagnostic framework for alzheimer’s disease. BMC Med Inform Decis Mak. 2023;23(1):137.

73. Vahed SZ, Khatibi SMH, Saadat YR, Emdadi M, Khodaei B, Alishani MM, et al. Introducing effective genes in lymph node metastasis of breast cancer patients using SHAP values based on the mRNA expression data. PLoS One. 2024;19(8):e0308531.

74. Walke D, Steinbach D, Kaiser T, Schönhuth A, Saake G, Broneske D, and Heyer R. SBC-SHAP: Increasing the Accessibility and Interpretability of Machine Learning Algorithms for Sepsis Prediction. J Appl Lab Med. 2025;10(5):1226–40.

75. Tanaka M, Kohjitani H, Yamamoto E, Morimoto T, Kato T, Yaku H, et al. Development of interpretable machine learning models to predict in-hospital prognosis of acute heart failure patients. ESC Heart Fail. 2024;11(5):2798–812.

76. Ma L, Ji L, Cheng Z, Geng X, and Ding Y. Developing an Explainable Prognostic Model for Acute Ischemic Stroke: Combining Clinical and Inflammatory Biomarkers With Machine Learning. Brain Behav. 2025;15(8):e70673.

