## Supplemental Material 1 for "Metabolic and Symptom-Based Signatures Distinguish Fibromyalgia from Osteoarthritis, Carpal Tunnel Syndrome, and Pain-Free Controls"

### **Inclusion / Exclusion Criteria**

The following inclusion and exclusion criteria were applied to all participants (healthy controls and clinical cohorts).

Inclusion Criteria:

- 21-85 years of age
- Ability to read and speak English

Exclusion Criteria:

- Individuals receiving or applying for compensation or disability and other aspects associated with potential secondary gain
- Inability to provide written informed consent
- Severe physical impairment (e.g., blindness, deafness, paraplegia)
- Co-morbid medical conditions that may significantly impair physical functional status
  - Non-skin malignancy
  - Autoimmune disorder
- Illicit drug or unreported opioid use (unreported opioid use would be considered opioid abuse and thereby exclusionary)
- Medical or psychiatric conditions that in the judgment of study personnel would preclude participation in this study
  - Malignancy
  - Psychosis
  - Suicidal ideation
  - Note that stable anxiety and depression are NOT exclusions
- Pregnant or nursing
- Liver conditions self-reported by the potential participant or medical record:
  - Liver failure
  - Self-reported liver cirrhosis
  - Self-reported hepatitis
- Uncontrolled diabetes
- Severe cardiovascular disease that is self-reported by the potential participant or medical record
  - History of myocardial infarction
  - Unstable angina
  - Severe coronary artery disease
  - Congestive heart failure
  - Severe valvular abnormalities

Additional relevant inclusion and exclusion criteria by cohort are listed below.

Fibromyalgia cohort:

- Inclusions:
  - Self-report physician diagnosis of FM
  - No minimum pain level required at time of enrollment
  - Current stable treatment regimen for the last 4 weeks
- Exclusions:
  - Any known autoimmune, inflammatory, infectious, or metabolic disorder that could contribute to FM

Pain-free Control cohort:

- Inclusions:
  - No current pain or a chronic pain condition.
  - Healthy controls will be age-, sex, and BMI-matched to the FM cohort.
  - No major diseases or diagnoses influencing pain or function.
  - Minor, stable, well-controlled disease states, such as hypertension, diabetes with normal blood glucose and without neuropathy, stable heart disease, and gastroesophageal reflux disease.
- Exclusions:
  - Chronic pain condition
  - 3 or greater on FM 2011 survey criteria
  - Neurologic disease influencing the central or peripheral nervous system

Hip & Knee Osteoarthritis cohort:

- Inclusions:
  - Self-reported physician diagnosis of hip or knee OA
  - No known comorbid pain/chronic pain condition (FM, CTS, RA)
- Exclusions:
  - Previous hip or knee arthroplasty on the same side / involved joint
  - Spinal stenosis or significant lumbar spinal disease
  - Other chronic pain condition, disease, or diagnosis that influences pain or function

Carpal Tunnel Syndrome cohort:

- Inclusions:
  - Self-reported physician diagnosis of CTS
  - No known comorbid pain/chronic pain condition (FM, OA, RA)
- Exclusions:
  - History of prior carpal tunnel release on the same side and are presenting with either recurrent or persistent carpal tunnel syndrome following previous release
  - Other chronic pain condition, disease, or diagnosis that influences pain or function

### **Supplemental Table S1. Pathway enrichment results for FM case versus CON.**

|  | Total | Expected | Hits | Raw p | Holm p | FDR |
| --- | --- | --- | --- | --- | --- | --- |
| Valine, leucine and isoleucine degradation | 7 | 0.578 | 3 | 0.0118 | 0.953 | 0.953 |
| Neomycin, kanamycin and gentamicin biosynthesis | 1 | 0.0826 | 1 | 0.0826 | 1 | 1 |
| Valine, leucine and isoleucine biosynthesis | 7 | 0.578 | 2 | 0.103 | 1 | 1 |
| Taurine and hypotaurine metabolism | 3 | 0.248 | 1 | 0.23 | 1 | 1 |
| Starch and sucrose metabolism | 3 | 0.248 | 1 | 0.23 | 1 | 1 |
| Tryptophan metabolism | 4 | 0.33 | 1 | 0.295 | 1 | 1 |
| Amino sugar and nucleotide sugar metabolism | 4 | 0.33 | 1 | 0.295 | 1 | 1 |
| Pentose phosphate pathway | 5 | 0.413 | 1 | 0.356 | 1 | 1 |
| Fructose and mannose metabolism | 5 | 0.413 | 1 | 0.356 | 1 | 1 |
| Galactose metabolism | 5 | 0.413 | 1 | 0.356 | 1 | 1 |
| Glycolysis / Gluconeogenesis | 6 | 0.495 | 1 | 0.411 | 1 | 1 |
| Glycine, serine and threonine metabolism | 7 | 0.578 | 1 | 0.463 | 1 | 1 |
| Pantothenate and CoA biosynthesis | 7 | 0.578 | 1 | 0.463 | 1 | 1 |
| Glyoxylate and dicarboxylate metabolism | 11 | 0.908 | 1 | 0.631 | 1 | 1 |

Abbreviations: FM case = Fibromyalgia cohort; CON = Pain-free control cohort; Holm p = Holm-Bonferroni adjustment; FDR = False Discovery Rate.

### **Supplemental Table S2. Pathway enrichment results for FM case versus CON, adjusted for age.**

|  | Total | Expected | Hits | Raw p | Holm p | FDR |
| --- | --- | --- | --- | --- | --- | --- |
| Valine, leucine and isoleucine degradation | 7 | 0.642 | 3 | 0.0163 | 1 | 1 |
| Selenocompound metabolism | 1 | 0.0917 | 1 | 0.0917 | 1 | 1 |
| Neomycin, kanamycin and gentamicin biosynthesis | 1 | 0.0917 | 1 | 0.0917 | 1 | 1 |
| Valine, leucine and isoleucine biosynthesis | 7 | 0.642 | 2 | 0.124 | 1 | 1 |
| Taurine and hypotaurine metabolism | 3 | 0.275 | 1 | 0.253 | 1 | 1 |
| Starch and sucrose metabolism | 3 | 0.275 | 1 | 0.253 | 1 | 1 |
| Tryptophan metabolism | 4 | 0.367 | 1 | 0.323 | 1 | 1 |
| Amino sugar and nucleotide sugar metabolism | 4 | 0.367 | 1 | 0.323 | 1 | 1 |
| Pentose phosphate pathway | 5 | 0.459 | 1 | 0.388 | 1 | 1 |
| Fructose and mannose metabolism | 5 | 0.459 | 1 | 0.388 | 1 | 1 |
| Galactose metabolism | 5 | 0.459 | 1 | 0.388 | 1 | 1 |
| Glycolysis / Gluconeogenesis | 6 | 0.55 | 1 | 0.447 | 1 | 1 |
| Glycine, serine and threonine metabolism | 7 | 0.642 | 1 | 0.5 | 1 | 1 |
| Pantothenate and CoA biosynthesis | 7 | 0.642 | 1 | 0.5 | 1 | 1 |
| Glyoxylate and dicarboxylate metabolism | 11 | 1.01 | 1 | 0.671 | 1 | 1 |
| Alanine, aspartate and glutamate metabolism | 12 | 1.1 | 1 | 0.705 | 1 | 1 |

Abbreviations: FM case = Fibromyalgia cohort; CON = Pain-free control cohort; Holm p = Holm-Bonferroni adjustment; FDR = False Discovery Rate.

### **Supplemental Table S3. Pathway enrichment results for FM case versus CTS.**

|  | Total | Expected | Hits | Raw p | Holm p | FDR |
| --- | --- | --- | --- | --- | --- | --- |
| Valine, leucine and isoleucine degradation | 7 | 1.67 | 4 | 0.0543 | 1 | 1 |
| Valine, leucine and isoleucine biosynthesis | 7 | 1.67 | 4 | 0.0543 | 1 | 1 |
| Pantothenate and CoA biosynthesis | 7 | 1.67 | 3 | 0.215 | 1 | 1 |
| Selenocompound metabolism | 1 | 0.239 | 1 | 0.239 | 1 | 1 |
| Glycerophospholipid metabolism | 1 | 0.239 | 1 | 0.239 | 1 | 1 |
| Nicotinate and nicotinamide metabolism | 1 | 0.239 | 1 | 0.239 | 1 | 1 |
| Biotin metabolism | 1 | 0.239 | 1 | 0.239 | 1 | 1 |
| Pentose phosphate pathway | 5 | 1.19 | 2 | 0.343 | 1 | 1 |
| beta-Alanine metabolism | 5 | 1.19 | 2 | 0.343 | 1 | 1 |
| Lysine degradation | 2 | 0.477 | 1 | 0.422 | 1 | 1 |
| Phenylalanine metabolism | 2 | 0.477 | 1 | 0.422 | 1 | 1 |
| Phenylalanine, tyrosine and tryptophan biosynthesis | 2 | 0.477 | 1 | 0.422 | 1 | 1 |
| Glycosylphosphatidylinositol (GPI)-anchor biosynthesis | 2 | 0.477 | 1 | 0.422 | 1 | 1 |
| Sphingolipid metabolism | 2 | 0.477 | 1 | 0.422 | 1 | 1 |
| Glycine, serine and threonine metabolism | 7 | 1.67 | 2 | 0.531 | 1 | 1 |
| Taurine and hypotaurine metabolism | 3 | 0.716 | 1 | 0.562 | 1 | 1 |
| Propanoate metabolism | 3 | 0.716 | 1 | 0.562 | 1 | 1 |
| Vitamin B6 metabolism | 3 | 0.716 | 1 | 0.562 | 1 | 1 |
| Arginine biosynthesis | 8 | 1.91 | 2 | 0.612 | 1 | 1 |
| Purine metabolism | 8 | 1.91 | 2 | 0.612 | 1 | 1 |
| Fatty acid biosynthesis | 4 | 0.954 | 1 | 0.67 | 1 | 1 |
| Pyrimidine metabolism | 4 | 0.954 | 1 | 0.67 | 1 | 1 |
| Histidine metabolism | 4 | 0.954 | 1 | 0.67 | 1 | 1 |
| Cysteine and methionine metabolism | 5 | 1.19 | 1 | 0.751 | 1 | 1 |
| Arginine and proline metabolism | 5 | 1.19 | 1 | 0.751 | 1 | 1 |
| D-Amino acid metabolism | 5 | 1.19 | 1 | 0.751 | 1 | 1 |
| One carbon pool by folate | 6 | 1.43 | 1 | 0.814 | 1 | 1 |
| Alanine, aspartate and glutamate metabolism | 12 | 2.86 | 2 | 0.835 | 1 | 1 |
| Glyoxylate and dicarboxylate metabolism | 11 | 2.62 | 1 | 0.958 | 1 | 1 |

Abbreviations: FM case = Fibromyalgia cohort; CTS = carpal tunnel cohort; Holm p = Holm-Bonferroni adjustment; FDR = False Discovery Rate.

### **Supplemental Table S4. Pathway enrichment results for FM case versus CTS, adjusted for age.**

|  | Total | Expected | Hits | Raw p | Holm p | FDR |
| --- | --- | --- | --- | --- | --- | --- |
| Valine, leucine and isoleucine degradation | 7 | 1.61 | 4 | 0.0472 | 1 | 1 |
| Valine, leucine and isoleucine biosynthesis | 7 | 1.61 | 4 | 0.0472 | 1 | 1 |
| Pantothenate and CoA biosynthesis | 7 | 1.61 | 3 | 0.196 | 1 | 1 |
| Selenocompound metabolism | 1 | 0.229 | 1 | 0.229 | 1 | 1 |
| Glycerophospholipid metabolism | 1 | 0.229 | 1 | 0.229 | 1 | 1 |
| Nicotinate and nicotinamide metabolism | 1 | 0.229 | 1 | 0.229 | 1 | 1 |
| Biotin metabolism | 1 | 0.229 | 1 | 0.229 | 1 | 1 |
| Pentose phosphate pathway | 5 | 1.15 | 2 | 0.323 | 1 | 1 |
| beta-Alanine metabolism | 5 | 1.15 | 2 | 0.323 | 1 | 1 |
| Lysine degradation | 2 | 0.459 | 1 | 0.408 | 1 | 1 |
| Phenylalanine metabolism | 2 | 0.459 | 1 | 0.408 | 1 | 1 |
| Phenylalanine, tyrosine and tryptophan biosynthesis | 2 | 0.459 | 1 | 0.408 | 1 | 1 |
| Glycosylphosphatidylinositol (GPI)-anchor biosynthesis | 2 | 0.459 | 1 | 0.408 | 1 | 1 |
| Sphingolipid metabolism | 2 | 0.459 | 1 | 0.408 | 1 | 1 |
| Glycine, serine and threonine metabolism | 7 | 1.61 | 2 | 0.507 | 1 | 1 |
| Taurine and hypotaurine metabolism | 3 | 0.688 | 1 | 0.546 | 1 | 1 |
| Propanoate metabolism | 3 | 0.688 | 1 | 0.546 | 1 | 1 |
| Vitamin B6 metabolism | 3 | 0.688 | 1 | 0.546 | 1 | 1 |
| Arginine biosynthesis | 8 | 1.83 | 2 | 0.587 | 1 | 1 |
| Purine metabolism | 8 | 1.83 | 2 | 0.587 | 1 | 1 |
| Fatty acid biosynthesis | 4 | 0.917 | 1 | 0.653 | 1 | 1 |
| Pyrimidine metabolism | 4 | 0.917 | 1 | 0.653 | 1 | 1 |
| Histidine metabolism | 4 | 0.917 | 1 | 0.653 | 1 | 1 |
| Cysteine and methionine metabolism | 5 | 1.15 | 1 | 0.736 | 1 | 1 |
| Arginine and proline metabolism | 5 | 1.15 | 1 | 0.736 | 1 | 1 |
| D-Amino acid metabolism | 5 | 1.15 | 1 | 0.736 | 1 | 1 |
| One carbon pool by folate | 6 | 1.38 | 1 | 0.799 | 1 | 1 |
| Alanine, aspartate and glutamate metabolism | 12 | 2.75 | 2 | 0.816 | 1 | 1 |
| Glyoxylate and dicarboxylate metabolism | 11 | 2.52 | 1 | 0.952 | 1 | 1 |

Abbreviations: FM case = Fibromyalgia cohort; CTS = carpal tunnel cohort; Holm p = Holm-Bonferroni adjustment; FDR = False Discovery Rate.

### **Supplemental Table S5. Pathway enrichment results for FM case versus OA.**

|  | Total | Expected | Hits | Raw p | Holm p | FDR |
| --- | --- | --- | --- | --- | --- | --- |
| Valine, leucine and isoleucine degradation | 7 | 1.03 | 3 | 0.0635 | 1 | 1 |
| Neomycin, kanamycin and gentamicin biosynthesis | 1 | 0.147 | 1 | 0.147 | 1 | 1 |
| Glycerophospholipid metabolism | 1 | 0.147 | 1 | 0.147 | 1 | 1 |
| Biotin metabolism | 1 | 0.147 | 1 | 0.147 | 1 | 1 |
| Valine, leucine and isoleucine biosynthesis | 7 | 1.03 | 2 | 0.273 | 1 | 1 |
| Lysine degradation | 2 | 0.294 | 1 | 0.273 | 1 | 1 |
| Glycosylphosphatidylinositol (GPI)-anchor biosynthesis | 2 | 0.294 | 1 | 0.273 | 1 | 1 |
| Sphingolipid metabolism | 2 | 0.294 | 1 | 0.273 | 1 | 1 |
| Arginine biosynthesis | 8 | 1.17 | 2 | 0.333 | 1 | 1 |
| Taurine and hypotaurine metabolism | 3 | 0.44 | 1 | 0.382 | 1 | 1 |
| Starch and sucrose metabolism | 3 | 0.44 | 1 | 0.382 | 1 | 1 |
| Lipoic acid metabolism | 3 | 0.44 | 1 | 0.382 | 1 | 1 |
| Citrate cycle (TCA cycle) | 9 | 1.32 | 2 | 0.392 | 1 | 1 |
| Histidine metabolism | 4 | 0.587 | 1 | 0.475 | 1 | 1 |
| Amino sugar and nucleotide sugar metabolism | 4 | 0.587 | 1 | 0.475 | 1 | 1 |
| Fructose and mannose metabolism | 5 | 0.734 | 1 | 0.555 | 1 | 1 |
| Galactose metabolism | 5 | 0.734 | 1 | 0.555 | 1 | 1 |
| Tyrosine metabolism | 5 | 0.734 | 1 | 0.555 | 1 | 1 |
| beta-Alanine metabolism | 5 | 0.734 | 1 | 0.555 | 1 | 1 |
| Pyruvate metabolism | 5 | 0.734 | 1 | 0.555 | 1 | 1 |
| Alanine, aspartate and glutamate metabolism | 12 | 1.76 | 2 | 0.556 | 1 | 1 |
| Glycolysis / Gluconeogenesis | 6 | 0.881 | 1 | 0.624 | 1 | 1 |
| Butanoate metabolism | 6 | 0.881 | 1 | 0.624 | 1 | 1 |
| Glycine, serine and threonine metabolism | 7 | 1.03 | 1 | 0.682 | 1 | 1 |
| Pantothenate and CoA biosynthesis | 7 | 1.03 | 1 | 0.682 | 1 | 1 |
| Purine metabolism | 8 | 1.17 | 1 | 0.732 | 1 | 1 |
| Glyoxylate and dicarboxylate metabolism | 11 | 1.61 | 1 | 0.841 | 1 | 1 |

Abbreviations: FM case = Fibromyalgia cohort; OA = osteoarthritis cohort; Holm p = Holm-Bonferroni adjustment; FDR = False Discovery Rate.

### **Supplemental Table S6. Pathway enrichment results for FM case versus OA, adjusted for age.**

|  | Total | Expected | Hits | Raw p | Holm p | FDR |
| --- | --- | --- | --- | --- | --- | --- |
| Valine, leucine and isoleucine degradation | 7 | 1.35 | 5 | 0.00278 | 0.225 | 0.225 |
| Valine, leucine and isoleucine biosynthesis | 7 | 1.35 | 4 | 0.0248 | 1 | 1 |
| Pantothenate and CoA biosynthesis | 7 | 1.35 | 3 | 0.129 | 1 | 1 |
| Selenocompound metabolism | 1 | 0.193 | 1 | 0.193 | 1 | 1 |
| Neomycin, kanamycin and gentamicin biosynthesis | 1 | 0.193 | 1 | 0.193 | 1 | 1 |
| Glycerophospholipid metabolism | 1 | 0.193 | 1 | 0.193 | 1 | 1 |
| Biotin metabolism | 1 | 0.193 | 1 | 0.193 | 1 | 1 |
| beta-Alanine metabolism | 5 | 0.963 | 2 | 0.246 | 1 | 1 |
| Lysine degradation | 2 | 0.385 | 1 | 0.35 | 1 | 1 |
| Phenylalanine metabolism | 2 | 0.385 | 1 | 0.35 | 1 | 1 |
| Phenylalanine, tyrosine and tryptophan biosynthesis | 2 | 0.385 | 1 | 0.35 | 1 | 1 |
| Glycosylphosphatidylinositol (GPI)-anchor biosynthesis | 2 | 0.385 | 1 | 0.35 | 1 | 1 |
| Sphingolipid metabolism | 2 | 0.385 | 1 | 0.35 | 1 | 1 |
| Taurine and hypotaurine metabolism | 3 | 0.578 | 1 | 0.477 | 1 | 1 |
| Starch and sucrose metabolism | 3 | 0.578 | 1 | 0.477 | 1 | 1 |
| Propanoate metabolism | 3 | 0.578 | 1 | 0.477 | 1 | 1 |
| Purine metabolism | 8 | 1.54 | 2 | 0.48 | 1 | 1 |
| Pyrimidine metabolism | 4 | 0.771 | 1 | 0.581 | 1 | 1 |
| Histidine metabolism | 4 | 0.771 | 1 | 0.581 | 1 | 1 |
| Amino sugar and nucleotide sugar metabolism | 4 | 0.771 | 1 | 0.581 | 1 | 1 |
| Fructose and mannose metabolism | 5 | 0.963 | 1 | 0.665 | 1 | 1 |
| Galactose metabolism | 5 | 0.963 | 1 | 0.665 | 1 | 1 |
| Arginine and proline metabolism | 5 | 0.963 | 1 | 0.665 | 1 | 1 |
| Tyrosine metabolism | 5 | 0.963 | 1 | 0.665 | 1 | 1 |
| D-Amino acid metabolism | 5 | 0.963 | 1 | 0.665 | 1 | 1 |
| Pyruvate metabolism | 5 | 0.963 | 1 | 0.665 | 1 | 1 |
| Alanine, aspartate and glutamate metabolism | 12 | 2.31 | 2 | 0.72 | 1 | 1 |
| Glycolysis / Gluconeogenesis | 6 | 1.16 | 1 | 0.732 | 1 | 1 |
| Glycine, serine and threonine metabolism | 7 | 1.35 | 1 | 0.787 | 1 | 1 |
| Arginine biosynthesis | 8 | 1.54 | 1 | 0.831 | 1 | 1 |
| Citrate cycle (TCA cycle) | 9 | 1.73 | 1 | 0.866 | 1 | 1 |
| Glyoxylate and dicarboxylate metabolism | 11 | 2.12 | 1 | 0.917 | 1 | 1 |

Abbreviations: FM case = Fibromyalgia cohort; OA = osteoarthritis cohort; Holm p = Holm-Bonferroni adjustment; FDR = False Discovery Rate.

### **Supplemental Table S7. Pathway enrichment results for FM+ versus FM-.**

|  | Total | Expected | Hits | Raw p | Holm p | FDR |
| --- | --- | --- | --- | --- | --- | --- |
| Valine, leucine and isoleucine degradation | 7 | 0.963 | 4 | 0.0066 | 0.534 | 0.534 |
| Valine, leucine and isoleucine biosynthesis | 7 | 0.963 | 3 | 0.0532 | 1 | 1 |
| Selenocompound metabolism | 1 | 0.138 | 1 | 0.138 | 1 | 1 |
| Neomycin, kanamycin and gentamicin biosynthesis | 1 | 0.138 | 1 | 0.138 | 1 | 1 |
| Glycerophospholipid metabolism | 1 | 0.138 | 1 | 0.138 | 1 | 1 |
| Glycosylphosphatidylinositol (GPI)-anchor biosynthesis | 2 | 0.275 | 1 | 0.257 | 1 | 1 |
| Sphingolipid metabolism | 2 | 0.275 | 1 | 0.257 | 1 | 1 |
| Taurine and hypotaurine metabolism | 3 | 0.413 | 1 | 0.361 | 1 | 1 |
| Starch and sucrose metabolism | 3 | 0.413 | 1 | 0.361 | 1 | 1 |
| Histidine metabolism | 4 | 0.55 | 1 | 0.452 | 1 | 1 |
| Tryptophan metabolism | 4 | 0.55 | 1 | 0.452 | 1 | 1 |
| Amino sugar and nucleotide sugar metabolism | 4 | 0.55 | 1 | 0.452 | 1 | 1 |
| Fructose and mannose metabolism | 5 | 0.688 | 1 | 0.53 | 1 | 1 |
| Galactose metabolism | 5 | 0.688 | 1 | 0.53 | 1 | 1 |
| Arginine and proline metabolism | 5 | 0.688 | 1 | 0.53 | 1 | 1 |
| beta-Alanine metabolism | 5 | 0.688 | 1 | 0.53 | 1 | 1 |
| D-Amino acid metabolism | 5 | 0.688 | 1 | 0.53 | 1 | 1 |
| Glycolysis / Gluconeogenesis | 6 | 0.826 | 1 | 0.598 | 1 | 1 |
| Glycine, serine and threonine metabolism | 7 | 0.963 | 1 | 0.656 | 1 | 1 |
| Pantothenate and CoA biosynthesis | 7 | 0.963 | 1 | 0.656 | 1 | 1 |
| Purine metabolism | 8 | 1.1 | 1 | 0.707 | 1 | 1 |
| Glyoxylate and dicarboxylate metabolism | 11 | 1.51 | 1 | 0.82 | 1 | 1 |
| Alanine, aspartate and glutamate metabolism | 12 | 1.65 | 1 | 0.848 | 1 | 1 |

Abbreviations: FM+ = Fibromyalgia positive, individuals from all cohorts who satisfied ACR FM Survey Diagnostic Criteria; FM- = Fibromyalgia negative, individuals from all cohorts who did not satisfy ACR FM Survey Diagnostic Criteria; Holm p = Holm-Bonferroni adjustment; FDR = False Discovery Rate.

### **Supplemental Table S8. Pathway enrichment results for FM+ versus FM-, adjusted for age.**

|  | Total | Expected | Hits | Raw p | Holm p | FDR |
| --- | --- | --- | --- | --- | --- | --- |
| Valine, leucine and isoleucine degradation | 7 | 1.09 | 4 | 0.0109 | 0.886 | 0.886 |
| Valine, leucine and isoleucine biosynthesis | 7 | 1.09 | 3 | 0.0747 | 1 | 1 |
| Selenocompound metabolism | 1 | 0.156 | 1 | 0.156 | 1 | 1 |
| Neomycin, kanamycin and gentamicin biosynthesis | 1 | 0.156 | 1 | 0.156 | 1 | 1 |
| Glycerophospholipid metabolism | 1 | 0.156 | 1 | 0.156 | 1 | 1 |
| Glycosylphosphatidylinositol (GPI)-anchor biosynthesis | 2 | 0.312 | 1 | 0.289 | 1 | 1 |
| Sphingolipid metabolism | 2 | 0.312 | 1 | 0.289 | 1 | 1 |
| Purine metabolism | 8 | 1.25 | 2 | 0.363 | 1 | 1 |
| Taurine and hypotaurine metabolism | 3 | 0.468 | 1 | 0.402 | 1 | 1 |
| Starch and sucrose metabolism | 3 | 0.468 | 1 | 0.402 | 1 | 1 |
| Histidine metabolism | 4 | 0.624 | 1 | 0.498 | 1 | 1 |
| Tryptophan metabolism | 4 | 0.624 | 1 | 0.498 | 1 | 1 |
| Amino sugar and nucleotide sugar metabolism | 4 | 0.624 | 1 | 0.498 | 1 | 1 |
| Fructose and mannose metabolism | 5 | 0.78 | 1 | 0.579 | 1 | 1 |
| Galactose metabolism | 5 | 0.78 | 1 | 0.579 | 1 | 1 |
| Cysteine and methionine metabolism | 5 | 0.78 | 1 | 0.579 | 1 | 1 |
| Arginine and proline metabolism | 5 | 0.78 | 1 | 0.579 | 1 | 1 |
| beta-Alanine metabolism | 5 | 0.78 | 1 | 0.579 | 1 | 1 |
| D-Amino acid metabolism | 5 | 0.78 | 1 | 0.579 | 1 | 1 |
| Glycolysis / Gluconeogenesis | 6 | 0.936 | 1 | 0.648 | 1 | 1 |
| One carbon pool by folate | 6 | 0.936 | 1 | 0.648 | 1 | 1 |
| Glycine, serine and threonine metabolism | 7 | 1.09 | 1 | 0.706 | 1 | 1 |
| Pantothenate and CoA biosynthesis | 7 | 1.09 | 1 | 0.706 | 1 | 1 |
| Glyoxylate and dicarboxylate metabolism | 11 | 1.72 | 1 | 0.86 | 1 | 1 |
| Alanine, aspartate and glutamate metabolism | 12 | 1.87 | 1 | 0.884 | 1 | 1 |

Abbreviations: FM+ = Fibromyalgia positive, individuals from all cohorts who satisfied ACR FM Survey Diagnostic Criteria; FM- = Fibromyalgia negative, individuals from all cohorts who did not satisfy ACR FM Survey Diagnostic Criteria; Holm p = Holm-Bonferroni adjustment; FDR = False Discovery Rate.

| **Supplemental Table S9 – Clinical characterization of individuals falsely identified as having FM.** | |
| --- | --- |
|  | **FM False Positive** |
| n | 57 |
| Age | 48.7 ± 13.1 |
| Sex (male / female) | 15 / 42 |
| BMI | 34.9 ± 9.5 |
| Number of comorbidities | 3.8 ± 2.1 |
| Cohort |  |
| CTS | 28 |
| OA | 21 |
| CON | 8 |
| ACR WPI | 2.8 ± 2.9 |
| ACR SSS | 5.8 ± 3 |
| ACR FM Severity Scale | 8.6 ± 4.8 |
| ACR FM+ | 11 |
| FIQR Function subscore | 8 ± 6.8 |
| FIQR Impairment subscore | 5.4 ± 5.3 |
| FIQR Symptom subscore | 21.2 ± 9.3 |
| FIQR Total Score | 34.6 ± 20 |
| BPI Worst Pain | 5 ± 2.8 |
| BPI Average Pain | 3.6 ± 2.4 |
| BPI Pain Severity | 3.2 ± 2.2 |
| BPI Pain Interference | 3.2 ± 2.5 |
| PROMIS Fatigue Profile 16 |  |
| Fatigue Experience | 57.5 ± 9.1 |
| Social Impairment | 57.9 ± 8.7 |
| Motivational Impairment | 59.2 ± 9 |
| Cognitive Impairment | 58.5 ± 9.8 |
| PROMIS Pain Interference 8a | 57.6 ± 8.6 |
| PROMIS Physical Function 8b | 41.6 ± 7.3 |
| Perceived Stress Scale | 17.4 ± 8.4 |
| CSQ Catastrophizing score | 7.6 ± 6.4 |
| MISCI | 47.7 ± 4.8 |
| PROMIS Anxiety 8a | 56.5 ± 9.7 |
| PROMIS Depression 8a | 53.3 ± 9.4 |
| PROMIS Satisfaction with Participation in Social Roles 4a | 42.3 ± 8.2 |
| PROMIS Sleep Related Impairment 8a | 58.2 ± 8.8 |
| PainDETECT Total Score | 17.4 ± 14.1 |
| RAPA aerobic score | 3.9 ± 1.2 |
| RAPA strength/flexibility score | 1.3 ± 1.2 |
| FM = fibromyalgia, ACR = American College of Rheumatology Diagnostic Survey, WPI = widespread pain index, SSS = symptom severity score, FIQR = Fibromyalgia Impact Questionnaire-Revised, BPI = Brief Pain Inventory, CSQ = Coping Strategies Questionnaire, MISCI = Multidimensional Inventory of Subjective Cognitive Impairment, RAPA = Rapid Assessment of Physical Activity. | |

### **Supplemental Figure S1. Visualization of enriched pathways when comparing FM case to a) CON, B) CTS, C) OA, and D) FM+ to FM- adjusted for age.**

**A**

**B**

**C**

**D**

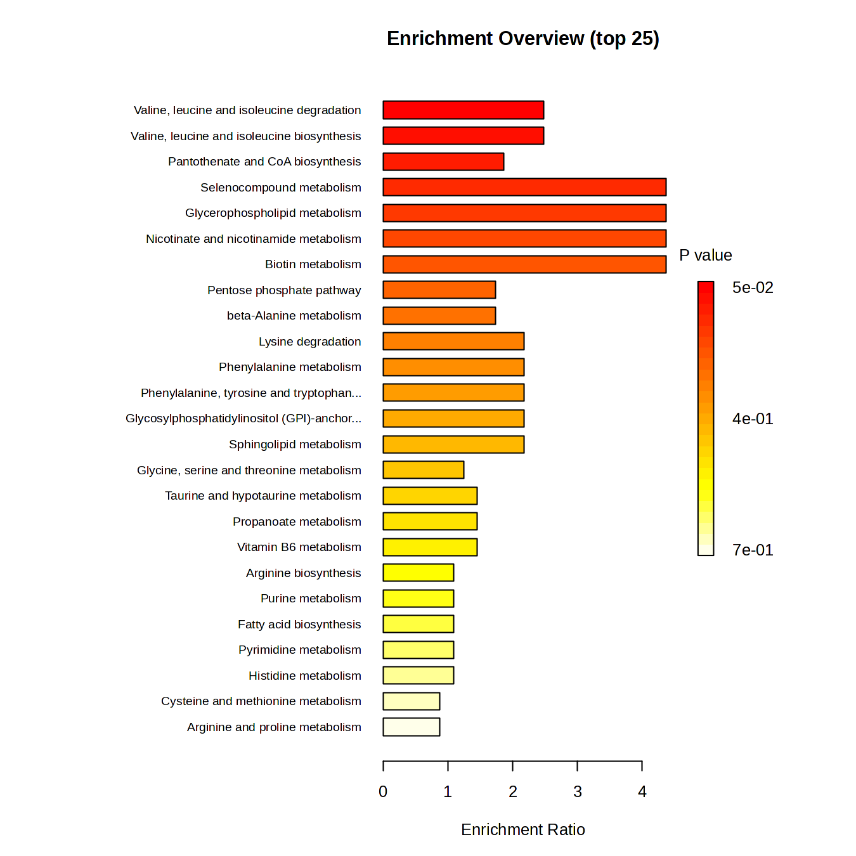

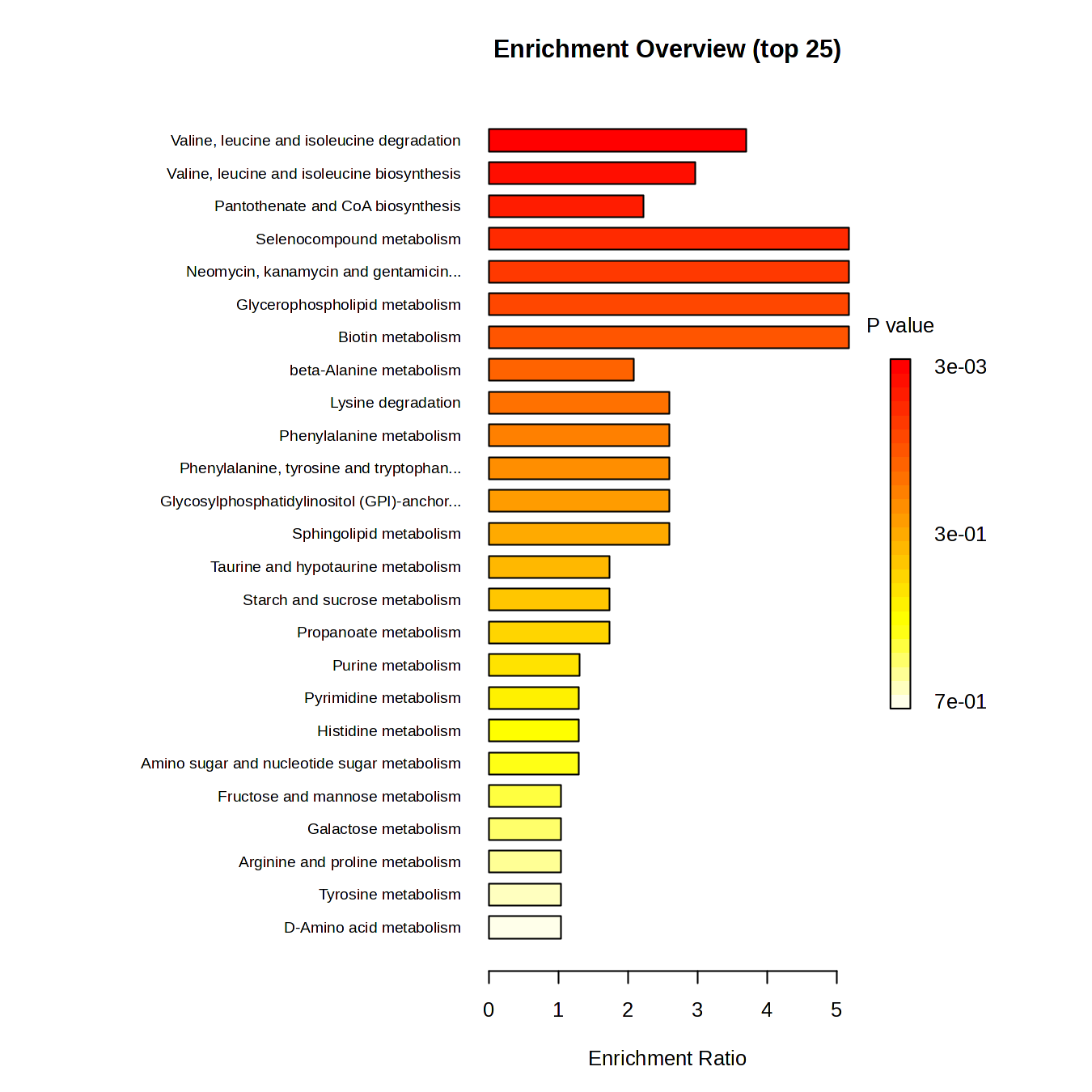

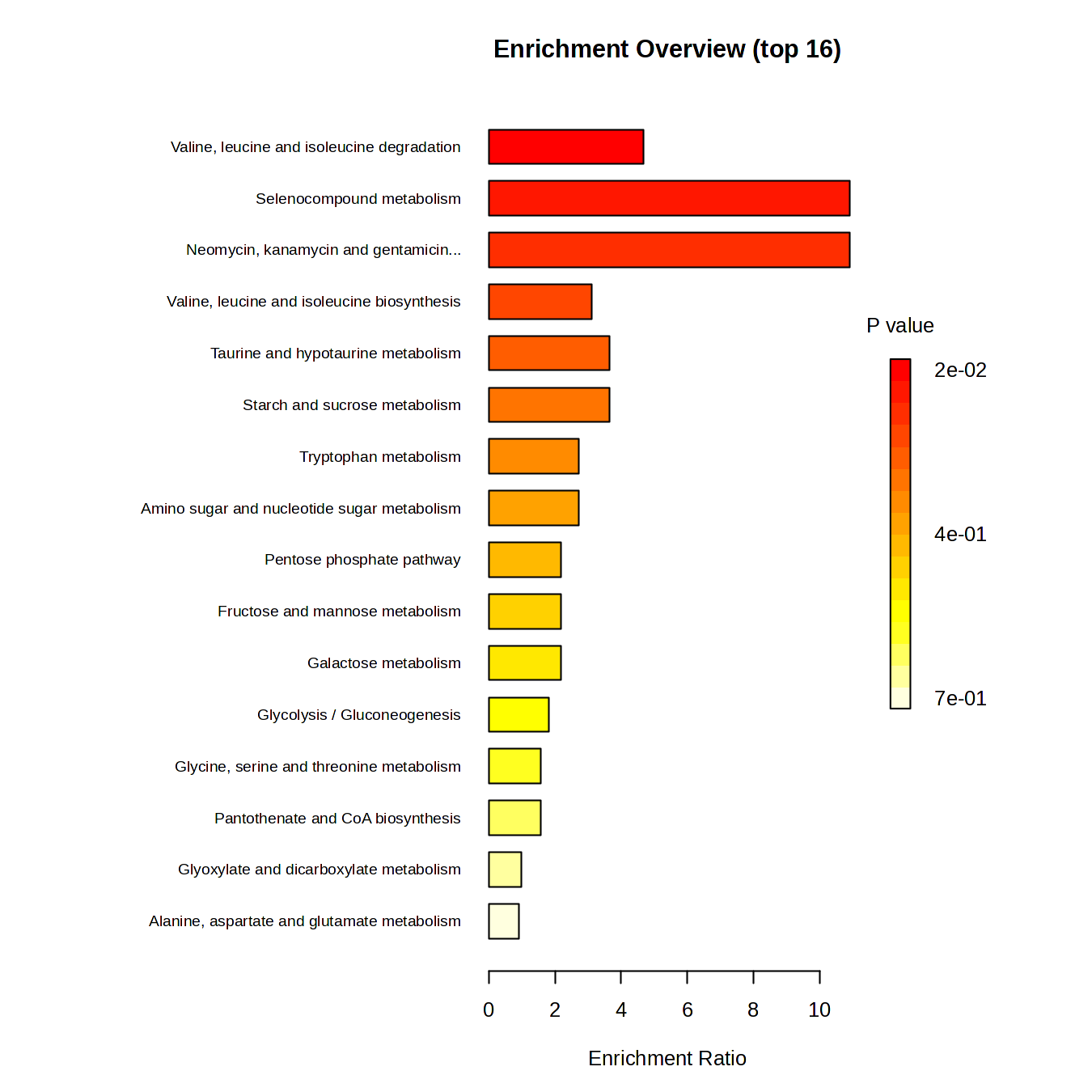

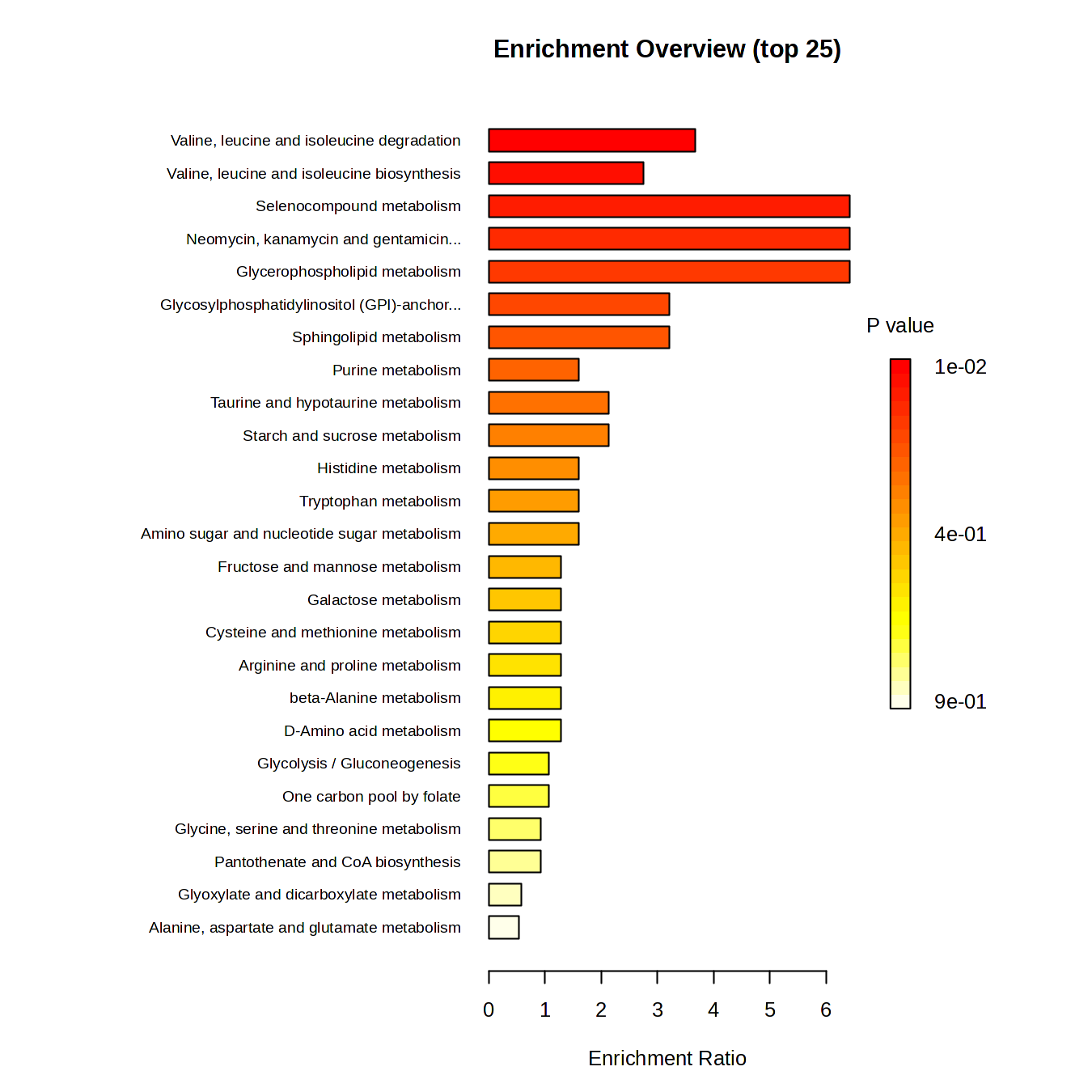

### **Supplemental Figure S2. Metabolites contributing to enriched pathways when comparing FM case to a) CON, B) CTS, C) OA, and D) FM+ to FM-.**

**A**

**B**

**C**

**D**

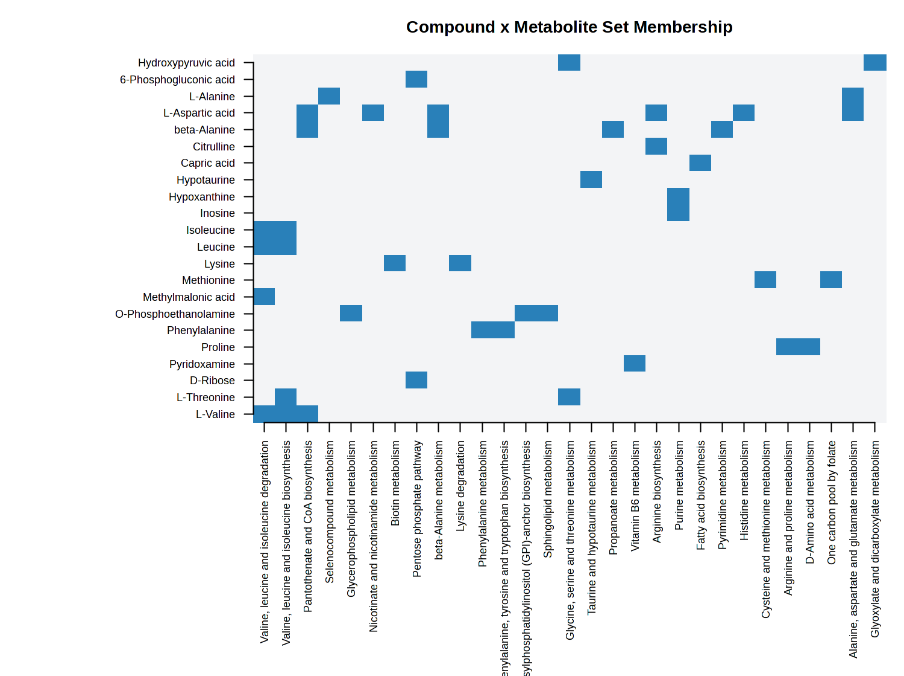

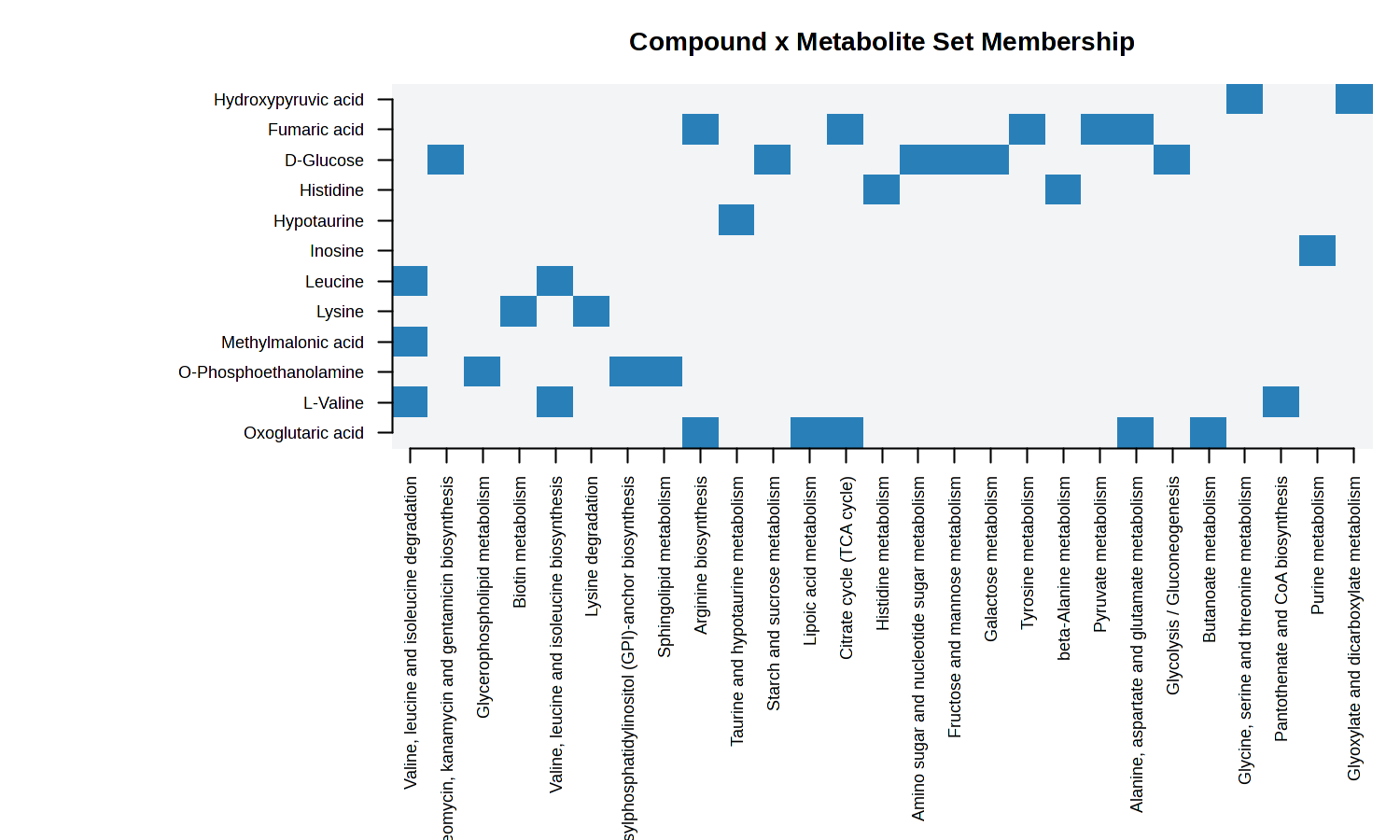

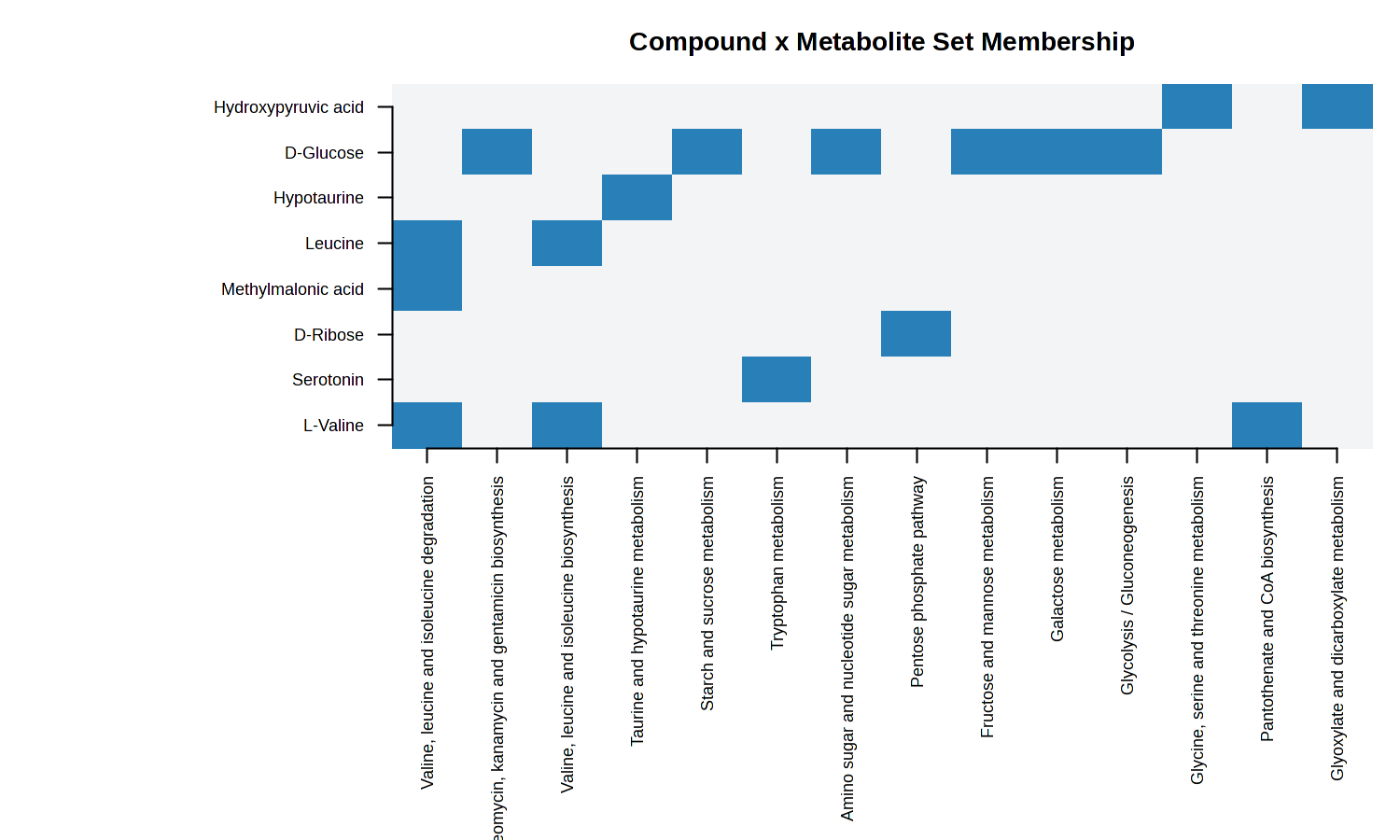

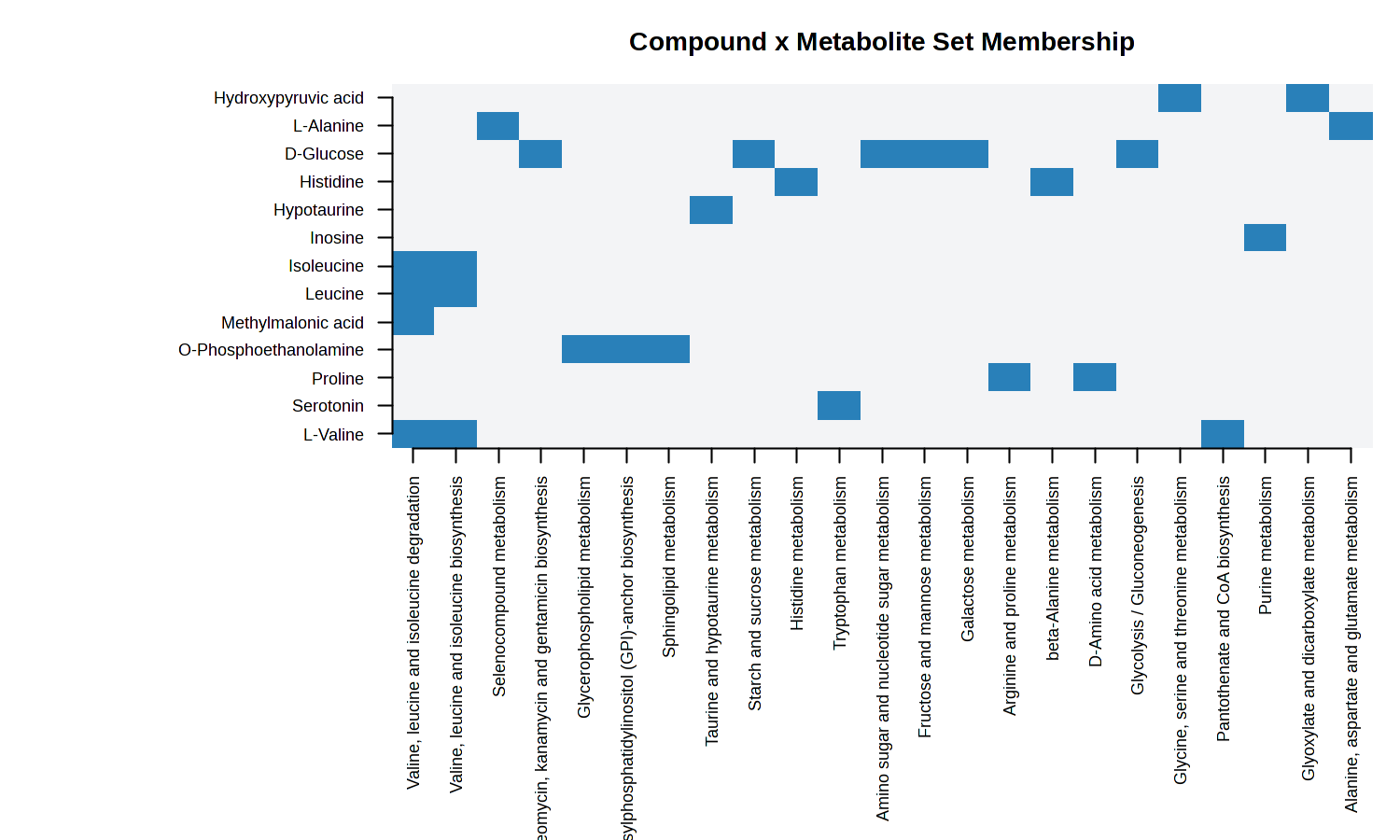

### **Supplemental Figure S3. Metabolites contributing to enriched pathways when comparing FM case to a) CON, B) CTS, C) OA, and D) FM+ to FM- adjusted for age.**

**A**

**B**

**C**

**D**

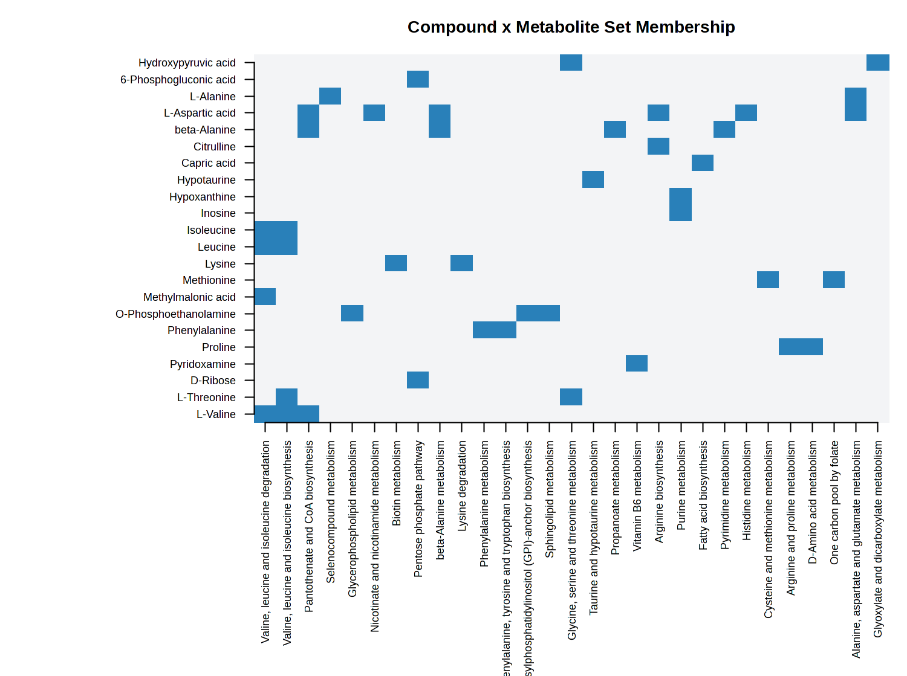

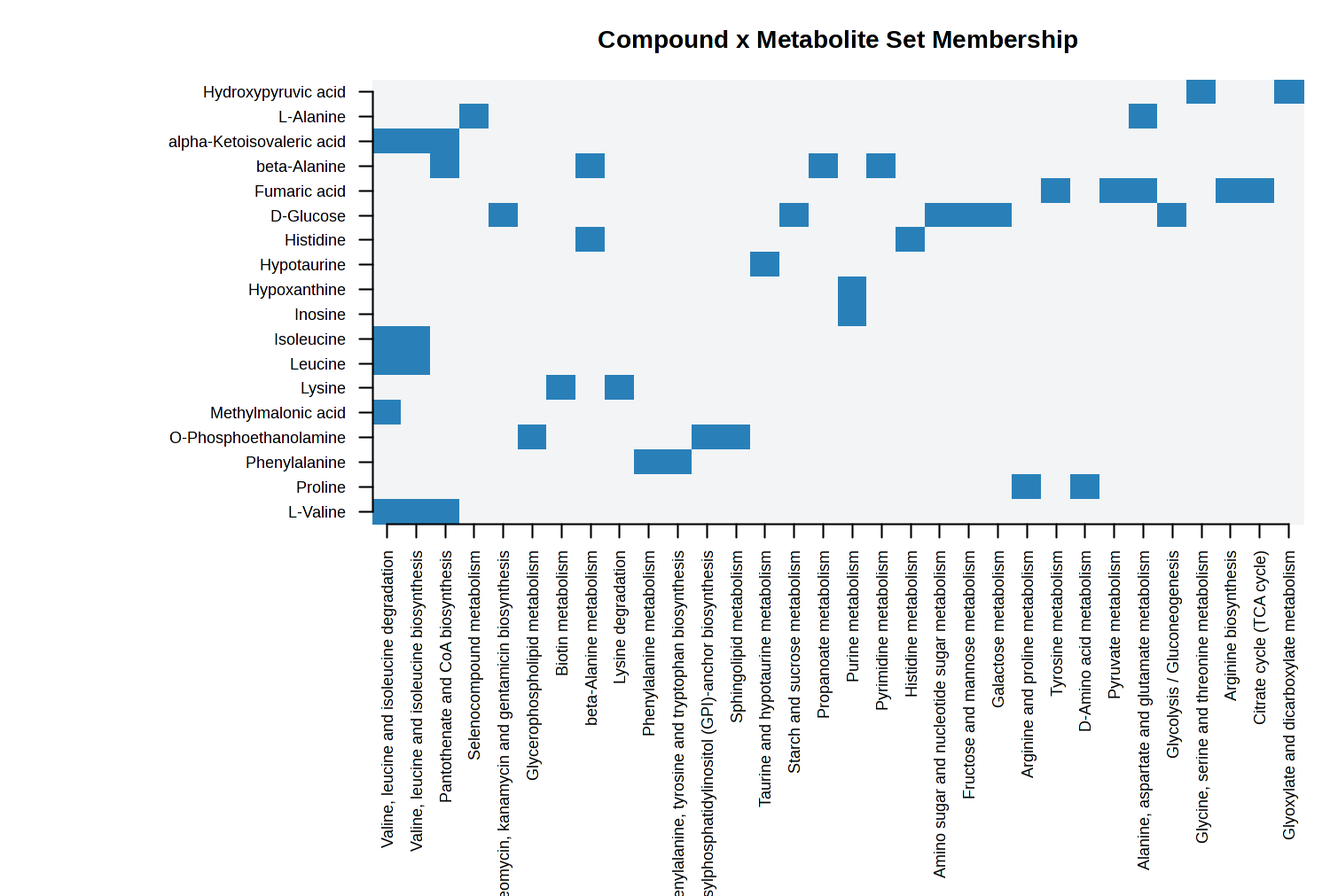

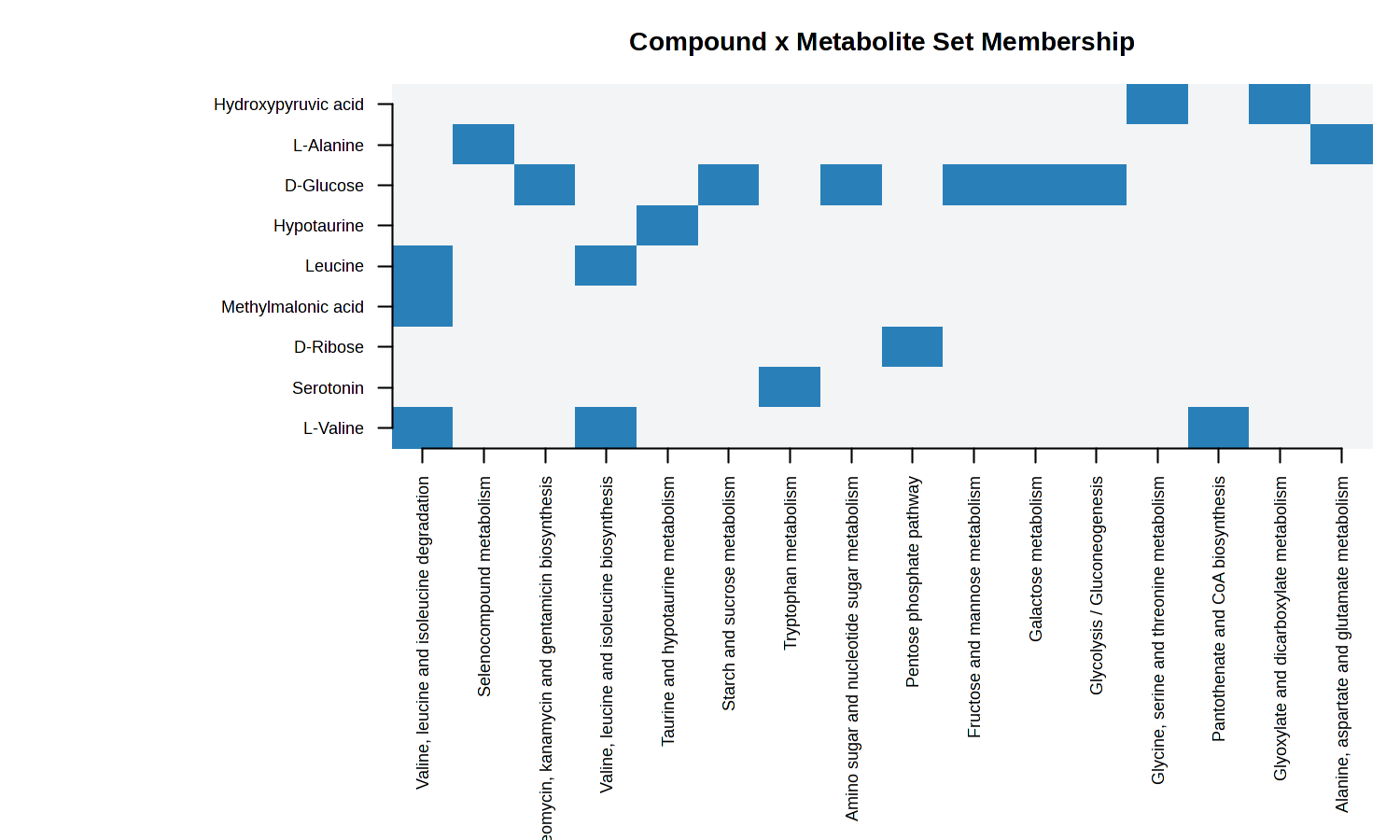

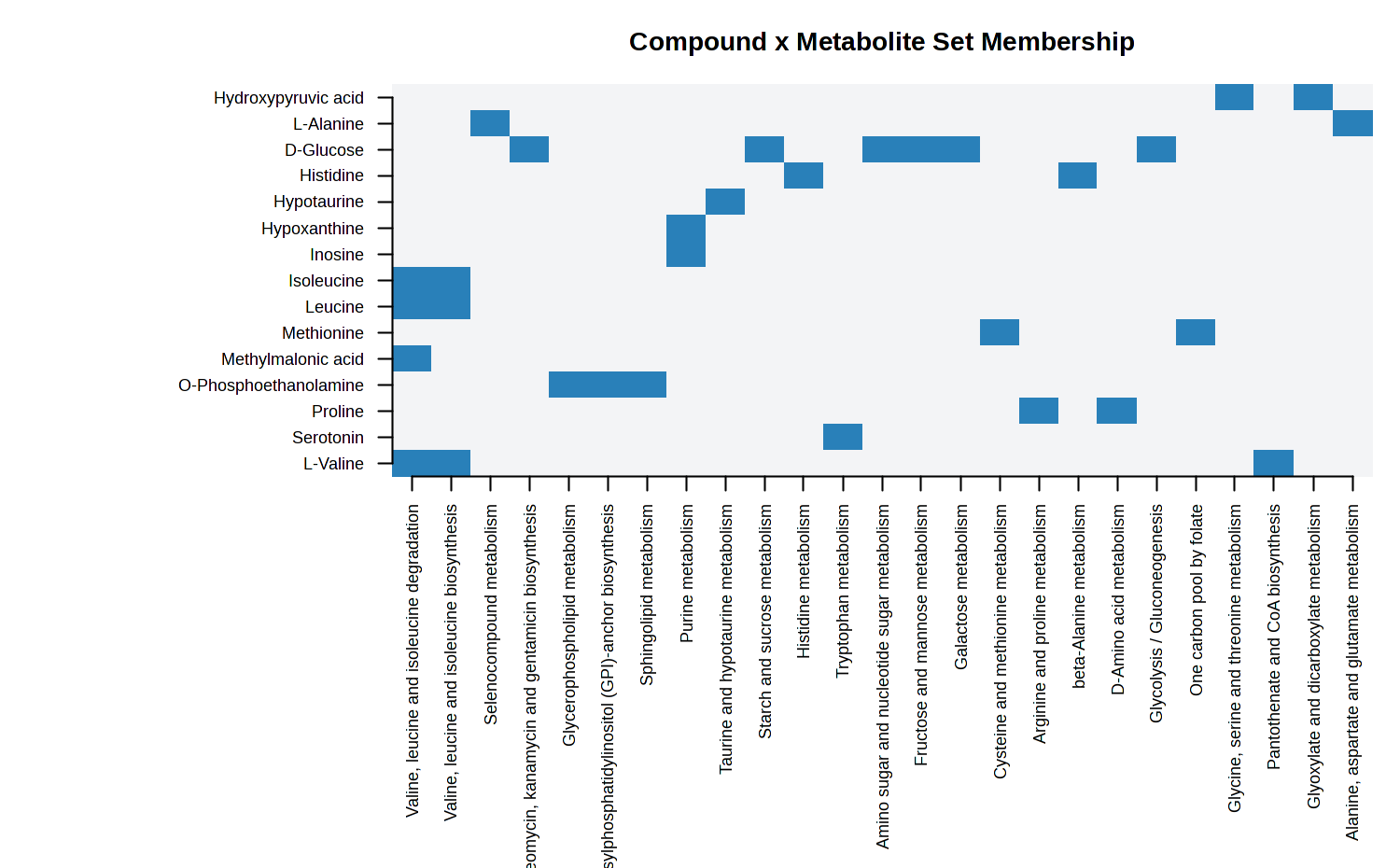
